# Communicating genomic data to microbiological and public health specialists: a customisable clinical genome report and its application to *Klebsiella pneumoniae*

**DOI:** 10.64898/2026.12.18.26369356

**Authors:** Charlene Rodrigues, Keith A. Jolley, Chiara Crestani, Martin Rethoret-Pasty, Kelly L. Wyres, Sylvain Brisse, Kathryn E. Holt

**Affiliations:** Department of Infection Biology, London School of Hygiene and Tropical Medicine, London, United Kingdom; Pathogen Genomics Programme, UK Health Security Agency, London, United Kingdom; Department of Paediatrics, Imperial College Healthcare NHS Trust, London, United Kingdom; Department of Biology, University of Oxford, Oxford, United Kingdom; Institut Pasteur, Université Paris Cité, Biodiversity and Epidemiology of Bacterial Pathogens, Paris, France; Department of Infectious Diseases, School of Translational Medicine, Monash University, Melbourne, Australia; Centre to Impact AMR, Monash University, Clayton, Australia

**Author notes:** Corresponding author: Charlene Rodrigues. equal contribution (Sylvain Brisse, Kathryn E. Holt).

**Keywords:** Clinical reports, reporting, AMR, Klebsiella, genomic epidemiology, infection prevention and control

## Abstract

**Background:** The increasing availability of bacterial whole genome sequence (WGS) data necessitates methods to report clinically relevant information extracted from genomes for professionals not trained in handling or interpreting genomic data. We aimed to develop multi-level customized genome reports appropriate for target users with different clinical, microbiological or public health requirements. We devised a data structure/generic format for genome report generation; and implemented clinical and technical reports for *Klebsiella* species genomic data.

**Methods:** As part of the KlebNET Genomic Surveillance Platform (GSP), we used an informal survey to database users to inform the development of genomic reports as part of service development (52 respondents from 31 countries). Based on the survey results, two single-genome reports, one clinical and one technical, were devised with tailored language and format, further refined through focus group testing (six sessions with clinicians, infection prevention and control teams, public health specialists from five countries, total 50 attendees). These reports were implemented for *Klebsiella* species using BIGSdb, code was generated to run bioinformatic tools (Kleborate, Kaptive and PlasmidFinder) and pull results into a report template to output as a PDF or html.

**Results:** The clinical report is designed for clinical purposes or action, with Section 1 focussed on traditional microbiological characteristics (appropriate for clinicians), and Section 2 for epidemiological purposes (for infection control and public health practitioners). The technical report provides detail on genomic data and quality metrics (for genomics specialists). The reporting code/format are available as open-source code suitable for adaptation and integration in other bioinformatics platforms/pipelines and for any bacterial species. These report formats have been integrated into the BIGSdb platform for the *Klebsiella pneumoniae* Species Complex.

**Conclusion:** We demonstrate how the complexity of genomic data can be made available in an automated and tailored manner to improve the clinical and public health impact of WGS for bacterial pathogens.

**Impact statement:** In 2026, pathogen genomics is not universally taught to undergraduate or postgraduate healthcare professionals in many settings in low- or high-income countries. As such, interpretation of genomic data remains challenging and underutilised in frontline healthcare and public health. Customised reporting of medically relevant pathogen genomic data is needed to suit the range of clinical and public health end-users, in all human, animal and environmental arenas. Conveying this information for antimicrobial resistant (AMR) pathogens is of key importance for swift action, e.g. infection prevention and control action in hospital-acquired outbreaks or international travel associated infections, e.g. multidrug resistant *Salmonella* Typhi. Here we address this gap by devising a customisable report format for use in public health or hospital settings, that can be integrated into existing digital architecture. We then illustrate its implementation through co-design for a key bacterial pathogen, *Klebsiella pneumoniae*. The clinical report is intended to be interpretable by healthcare professionals with no previous experience with genomic data, whilst the technical report provides full information for more specialist users.

**Data summary:** A genome report plugin was developed for implementation into the BIGSdb-Pasteur platform *Klebsiella database*, hosted at https://bigsdb.pasteur.fr. The plugin code is open source, distributed under a GNU General Public License v3.0 and available at https://github.com/kjolley/Klebsiella_reports (https://doi.org/10.5281/zenodo.19661581).

## Introduction

Pathogen sequencing had become an important part of research and practice in microbiology and clinical infectious diseases long before the COVID-19 pandemic [1]. This pandemic, however, highlighted the capabilities of pathogen genomics to deliver rapid, high-resolution information driving public health action, with increased accessibility to a non-genomics specialist audience. Further, it expedited the availability of genome sequencing resources into low- and middle-income settings, where limited microbiology services were previously available to health institutions. The end-to-end genomic pathway for pathogen sequencing in clinical and public health sectors consists of multiple processes, starting with sample collection, microbiological culture/preparation, DNA/RNA sequencing, bioinformatic analysis, genome reporting, linkage to clinical and epidemiological data and ending with practitioner data interpretation and actions. Analogous activities in the clinical setting, for example species identification or antimicrobial susceptibility testing, are highly quality-controlled and typically accredited for assurance purposes [2].

Integrating whole genome sequencing (WGS) into clinical practice requires methods to report relevant information extracted from genomes to end-users with varying genomics expertise. Within the healthcare setting, the range of end-users includes clinical microbiologists/virologists, physicians, nurses, public health specialists, and epidemiologists. In 2026, pathogen genomics remains a subject that is not universally taught at undergraduate or postgraduate level to these professionals in the majority of settings, and given its rapid pace of change and novel knowledge on the genotype-phenotype links, even those who studied at a postgraduate level require regular educational updates [1]. As such, tailored reporting of medically relevant pathogen genomic data is needed to suit the range of end-users for implementation in clinical practice. The need for flexibility in genome reporting and for tailored reports according to stakeholder’s background and purposes was highlighted in a previous survey [3].

There has been a lack of co-ordinated development for clinical reporting of genomic data across the genomic epidemiology community despite it being highlighted as an issue in 2020 with other formal recommendations [4]. The most extensive literature to date for pathogen genomic reporting is in the field of tuberculosis (TB) genomics. Public health agencies in the US, Canada and UK were early adopters of regional and national programmes for TB genomics to contribute to identifying transmission chains and antimicrobial resistance (AMR) genotype-phenotype interactions to predict AMR and inform treatment. As such, there was a concerted effort to develop a standardised reporting framework, taking into consideration the useful content and minimal data reporting that was required [5]. Alongside this, there was extensive consideration about how to convey these data, both visually and through appropriate language and terminology, to the range of experts that would need to use it [6]. However, despite development of this species-specific report, there remain limitations in automated report generation and global uptake of standardised reporting formats. For other pathogens or groups of pathogens there is no current standard framework for reporting genomic data.

An important consideration is the need to decouple bioinformatics pipelines from the reporting of their outputs, whereby fields in a standardised genome report format could be populated by results derived from various bioinformatics tools that offer distinct typing information (e.g. an AMR tool vs a lineage-typing tool) or alternative methods to generate equivalent typing data (e.g. different AMR genotyping tools). Such decoupling would facilitate standardisation of the report format, which can be operationalised differently in different settings depending on local computational resources and preferences. Notably, this approach requires interoperability of bioinformatic outputs, demonstrated by standards such as the hAMRonization approach, which provides a unified data standard and conversion tool for reporting of AMR determinants detected from genomic data using 18 different bioinformatics tools [7].

Here we aimed to develop a similar model for single-level genome reporting of different pathogens, using a modular approach to select relevant data to report, dependent on the types of information needed for a specific pathogen (e.g. AMR determinants are likely useful for all bacterial pathogens, but plasmids may not be relevant for some) and potential healthcare end-users of the data. The data could be extracted from genomes using any bioinformatic pipeline but coded into a basic template that ensures consistency and most importantly, standardised translation to clinical non-genomics specialists.

To further develop genomic data communication on the public genomics platform Bacterial Isolate Genome Sequence database (BIGSdb), we developed a species agnostic multi-level customized genome reports balancing the need to convey technical, complex data with clarity and efficiency for different clinical requirements and expertise. This reporting template approach was designed to be leveraged for use with other organisms and target user groups. An automated report creation workflow was developed, along with supporting functionality to interpret the results, applicable to any bacterial species/genus. These novel tools were implemented into BIGSdb-Pasteur platform, as part of KlebNET-GSP (Genomic Surveillance Platform).

## Methods

### Generic report design

An initial service development survey was issued to users of the BIGSdb at Institut Pasteur (BIGSdb-Pasteur, https://bigsdb.pasteur.fr/) to inform the development of the online platform, in 2023. The results (anonymous) were used to design the first iteration of customised reports, which were stratified into level I (clinical), level II (epidemiological) and level III (genomic), based on the breadth of expertise of the survey respondents and from our existing understanding of the specialists working in genomics in clinical settings. Each report included essential fields for non-genome-derived information about isolate provenance, including patient demographic data (lab isolate number linked to patient date, location of sample collection) and isolate data (source type host, tissue sampled). Details describing the sequence data itself were also required on each report, including: accession number; sequencing platform; assembly quality information (number of contigs, total assembly size, N50); genome report date; details of upstream software and versions used to derive genotypic data.

To populate each report with appropriate information relevant to the necessary expert level, data fields were associated with specific professional tasks in a hospital and public health setting. Each data field selected for inclusion in each draft report was presented in a way that aimed to ensure it could be interpreted quickly and accurately by users with no training in microbial genomics.

A series of workshops were then undertaken with different focus groups, to gain feedback and refine the draft report format. With each group, a simulated hospital outbreak scenario was introduced and the populated genome reports presented as part of an infection control investigation. Six focus groups were held, with attendees including clinicians (paediatric and adult doctors and nurses), microbiologists, and public health specialists in the UK, South Africa, Uganda, and Australia (n=50) to trial these draft level I, II and III reports. Focus group members provided feedback on how they could use the information in the reports to guide their clinical actions, and on the structure, content and language used in the report, both during the focus group and anonymously through an online survey after the event. This information was synthesised via manual review, and used to further refine the structure, content and language/communication of the reports. Additional expert input was sought from AMR genomics specialists to assess handling and presentation of AMR determinants, to ensure accuracy of the information conveyed. As a result of feedback from the workshops, the level I and II formats were merged into a single clinical report format, with sections for a microbiological focus and an epidemiological focus; and the level III format was extended to create a more detailed echnical report with more information about the genome sequence and quality control metrics, to serve as a laboratory reference of the data extracted at that time.

### Customising for KpSC: Identification of epidemiologically important clones

Focus groups identified the value in highlighting certain bacterial lineages/clones that were known to have particular public health or clinical importance, as these may not be well recognised by those who were not subject matter experts. We therefore introduced functionality to flag when a genome belongs to a known hypervirulent or high-risk multidrug resistant clone. Hypervirulent clones were identified from existing literature as sublineages (SL): SL23, SL65, SL66, SL86, and SL380 [8–13], defined by core genome (cg) MLST and Life Identification Number (LIN) codes [14–16]. Members of these clones generally carry a full complement of hypervirulence-associated determinants (siderophores aerobactin, salmochelin, yersiniabactin plus the *rmp* locus conferring hypermucoidy) and have been shown to cause hypervirulent infections (e.g. liver abscess) in humans [8]. Two *K. pneumoniae* subspecies associated with unique pathotypes have also been described, these are subsp. *rhinoscleromatis* (corresponding to sublineage SL10032) and subsp. *ozaenae* (sublineages SL91 and SL10031)[17]. Multidrug resistance is widespread in *K. pneumoniae,* however a small number of SLs have been defined as ‘high-risk’ based on association with nosocomial outbreaks: SL258, SL14, SL15, SL37, SL307, SL101, SL147; within SL17, clonal groups (CGs) 16 and 17 only [8, 18–22]. These clone definitions will be subject to update and refinement in future, through systematic analysis by the KlebNET-GSP Epidemiology Consortium.

### Customising for KpSC: Identification of related isolates for outbreak analysis

LIN codes [15] are derived from cgMLST and provide a stable nomenclature to annotate the relationships between strains at fixed allelic distances. These schemes have now been devised for a number of clinically relevant priority pathogens [23–27]. In the outbreak analysis section of the genome reports, KpSC isolates present in BIGSdb that share the same 8-digit LIN code prefix (i.e. differing only at the last two digits, signifying identical at all but 2 alleles of the 629 cgMLST loci) are listed, along with their identifier, country of origin and year. This section could in principle be adapted for public health or hospital use to highlight linked cases within a facility’s own private database.

### Generic report generation

BIGSdb supports storing the results of any third-party analysis associated with an isolate record as a JSON-formatted object. Fields within these analyses can be registered by database administrators to make them searchable within the web interface or the JSON object can be passed to a templating engine to facilitate the display of formatted information extracted from it. A BIGSdb reports plugin was developed that can take selected results for any isolate and generate an HTML document using the Perl Template Toolkit templating engine [28], and a set of template files. These results can include all provenance and phenotypic information, attributes of the genome assembly, typing information extracted from the assembly, lists of related records based on the clustering of their assemblies, quality assurance information, and third-party analysis results. The formatting, fonts, colour, and spacing of reports can be controlled using a cascading stylesheet (CSS) file loaded from the HTML output. An equivalent PDF file is also generated by WeasyPrint [29] using the HTML report as its input. A configuration file is used to define which template and stylesheet to use for a report and to set any requirements, such as minimum quality assurance thresholds, and analyses that must have been run, for that report to be generated.

### Customising for KpSC: KpSC report generation

For application to KpSC, templates were developed for the BIGSdb reports plugin (https://github.com/kjolley/Klebsiella_reports). The version described in this manuscript is v1.0 (DOI: 10.5281/zenodo.19661581). These require that Kleborate [30], Kaptive [31], and PlasmidFinder [32] be run against isolates within the database using their respective BIGSdb plugins and their output stored within the database as JSON objects as described. Separate template files were used to distinguish: (i) logic, e.g. defining which fields (if present) or which specific values would indicate particular phenotypes, and (ii) layout.

The clinical report is populated if the genome quality is acceptable, as per the criteria developed by KlebNET to support reliable typing results for MLST, cgMLST, virulence and AMR gene typing [33] with assembly metrics pulled from BIGSdb. If quality is not acceptable, the technical report only will be populated. In the clinical report, K and O typing results (from Kaptive) are only populated if their confidence is graded ‘Typeable’; results graded ‘Untypeable’ are suppressed from the clinical report but are available in the technical report. From each isolate record in BIGSdb with a linked genome sequence, both clinical and technical reports can be downloaded for individual genomes in PDF form or viewed as an HTML webpage (Figure 1) when using BIGSdb through the isolate record page, navigating to the Tools section and Export, Reports.

**Figure 1:**
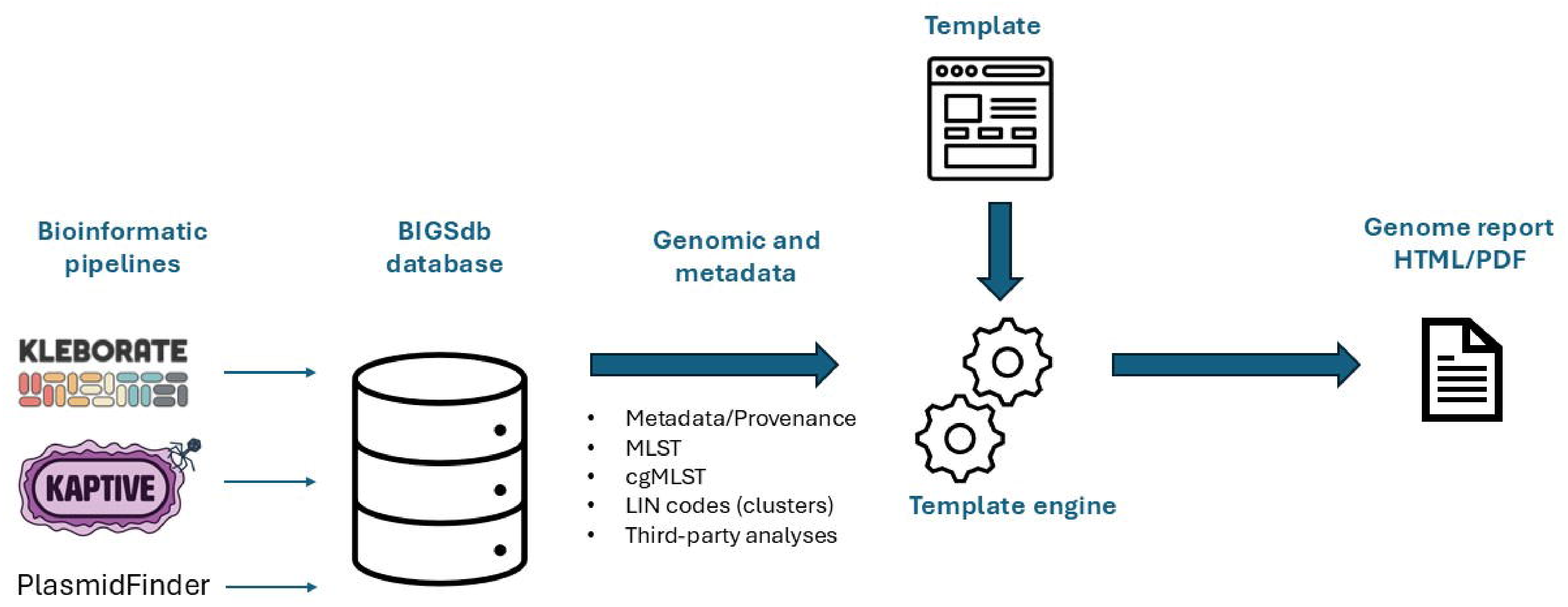
Bioinformatic tools Kleborate, Kaptive and PlasmidFinder were used to extract relevant information from *Klebsiella* isolates and the data stored in BIGSdb. This stored genomic data and associated provenance and metadata, was fed into a templating engine, allowing display in the desired genome reporting template, which can be used as a PDF or TML file. Template icon created by srip – Flaticon. BIGSdb = Bacterial Isolate Genome Sequence Database

## Results

### Generic report structure and content

There were 52 respondents to the online survey of BIGSdb users over a 4-month period in 2023, with respondents representing all continents and had expertise with over 40 species of microorganisms. Draft genome reports were developed using these data, appreciating that the two different clinical user groups (hospital-based vs public health) had different uses for the data. Hospital-based clinical staff are primarily concerned with generating and interpreting genomic data for individual patient microbiological samples (taxonomy confirmation, typing data e.g. MLST, capsular typing), or for an unusual phenotype (e.g. AMR genotype to support phenotypic testing, virulence factors) that may inform actions including antimicrobial decisions, severity/infection complications assessment and management. Infection control or public health professions are primarily concerned with interpreting genomic data for groups of isolates and similarity amongst them, to rule in/out cases from transmission chains, i.e. in nosocomial infections and suspected outbreaks investigation necessary in a hospital setting by infection prevention and control specialists, or by public health professionals in the case of multi-site outbreaks. Their needs required information including LIN codes to assess allelic differences between genomes, or to assess plasmid-mediated AMR transmission in outbreaks. As such, the clinical report reflects the need for information to address these two different scenarios in Section 1 and 2 respectively, with the genomic typing data content identified from the surveys (Table 1) added to the relevant report section, with a lay description and references. A summary box was included to cover the features most relevant to Sections 1 and 2 of the report respectively, with the aim of improving healthcare user engagement.

**Table 1:** Reported genomic content distribution across the different reporting templates. Each characteristic can be shown on the Clinical genome report, in either or both of Section 1: Clinical microbiology or Section 2: Public health and Infection prevention and control, and/or Technical genome report, depending on the relevance. *shows where there is additional quality related information provided for the genomic data extracted. IPC=infection prevention and control; MLST=multilocus sequence typing; LIN=Life Identification Number.

|  | **Clinical report** |  | **Technical report** |
|  | **Section 1: Clinical microbiology** | **Section 2: Public health and IPC** |  |
|---|---|---|---|
| Genome provenance (isolate identifier, date, location) | x | - | x |
| Isolate source type and tissue sampled | x | - | x |
| Sequencing methodology | - | - | x |
| Genome quality summary | x | - | x |
| Genome quality metrics | - | - | x |
| Software version control | - | - | x |
| Lay summaries | x | x | x |
| Species identification | x | - | x * |
| Antimicrobial resistance determinants | x | - | x* |
| MLST | x | x | x |
| cgMLST | - | x | x |
| LINcode | - | x | x |
| Capsular typing | x | - | x* |
| Virulence factors | x | - | x* |
| Plasmid typing | - | x | x* |
| Outbreak analysis | - | x | x* |

The technical report arose from input predominantly from the microbiology specialists in focus groups, who were mindful of quality assurance of microbiological results and awareness of interpretation based on the limitations of testing. The technical report is therefore designed to fulfil the need of laboratory specialists giving advice on further interpretation of a result to frontline clinicians including: (i) quality of the sequence data being assessed; (ii) ability to make decisions using the results based on confidence in the data, and (iii) genotyping software and versions as these adapt over time. As such, information to address this was included in the technical report (Table 1).

### Generic report format

The reports were designed to resemble typical microbiology reports that are familiar to the professional target audience, and in line with the work that has been done in the genome reporting field to date. Further, genome reports were refined to incorporate evidence and good practice of content and layout using existing ontology in the field [34, 35]. The data reported on the clinical reports was only populated if the quality threshold of “acceptable” was reached using consensus definitions, e.g. *Klebsiella* species based on the quality metrics defined by the KlebNET-GSP consortium. This was done to ensure that the non-genomics specialist users did not have to assess the quality themselves prior to interpretation, with a limited understanding of the standard metrics used for this. On the technical report, all genotyping and quality information is reported, with the confidence indices (e.g. degree of identity or alignment) reported too where available.

### Customising for KpSC: species specific optimisation and implementation on BIGSdb

Focus group testing of the initial draft reports highlighted two areas of relevance to clinical application that shaped the final report content when applied to KpSC (Figures 2 and 3). Firstly, AMR determinants and prediction of phenotypic susceptibility. Unlike for TB, where there are biological reasons for good correlation between AMR genotype and antimicrobial susceptibility phenotype, and extensive work has been done to catalogue this, this is not the case for most other species of bacteria, though such work is underway [36, 37]. Therefore, it was decided to convey that this report of AMR genomic determinants should be interpreted in conjunction with phenotypic data where possible.

**Figure 2:**
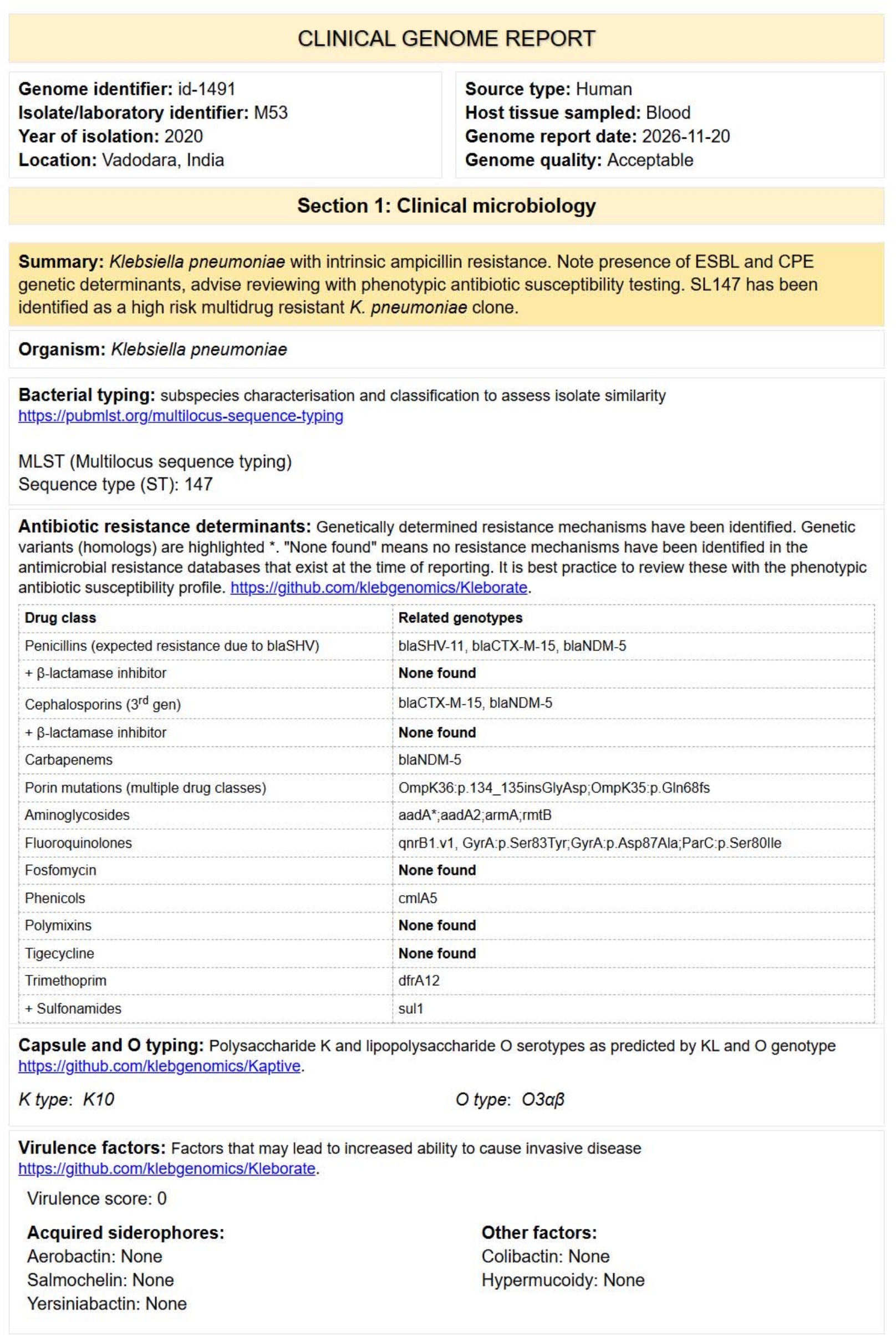
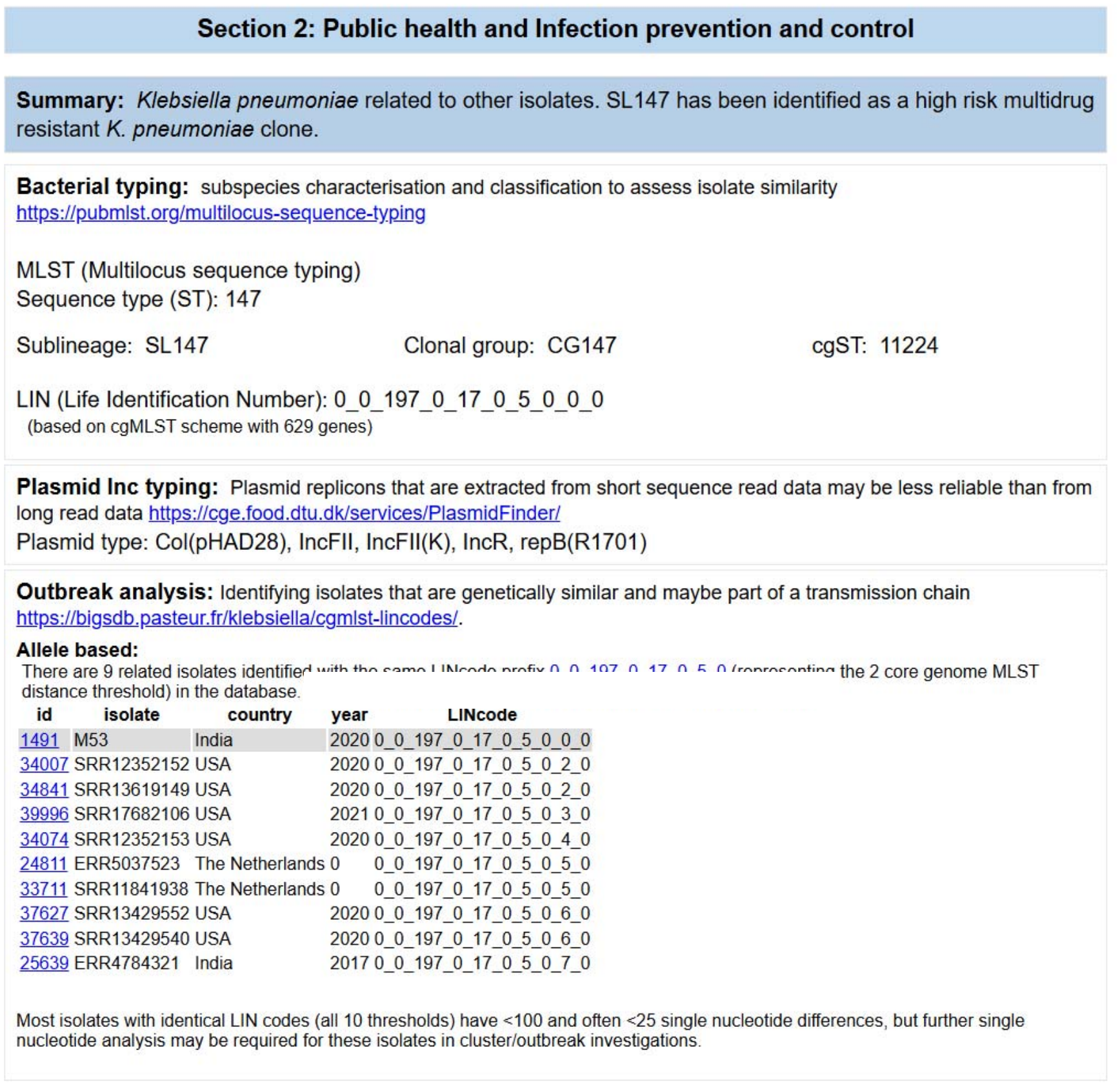
The clinical genome report, with two sections: Section 1: Clinical microbiology and Section 2: Public health and Infection prevention and control, available here: https://bigsdb.pasteur.fr/cgi-bin/bigsdb/bigsdb.pl?page=info&db=pubmlst_klebsiella_isolates&id=1491

**Figure 3:**
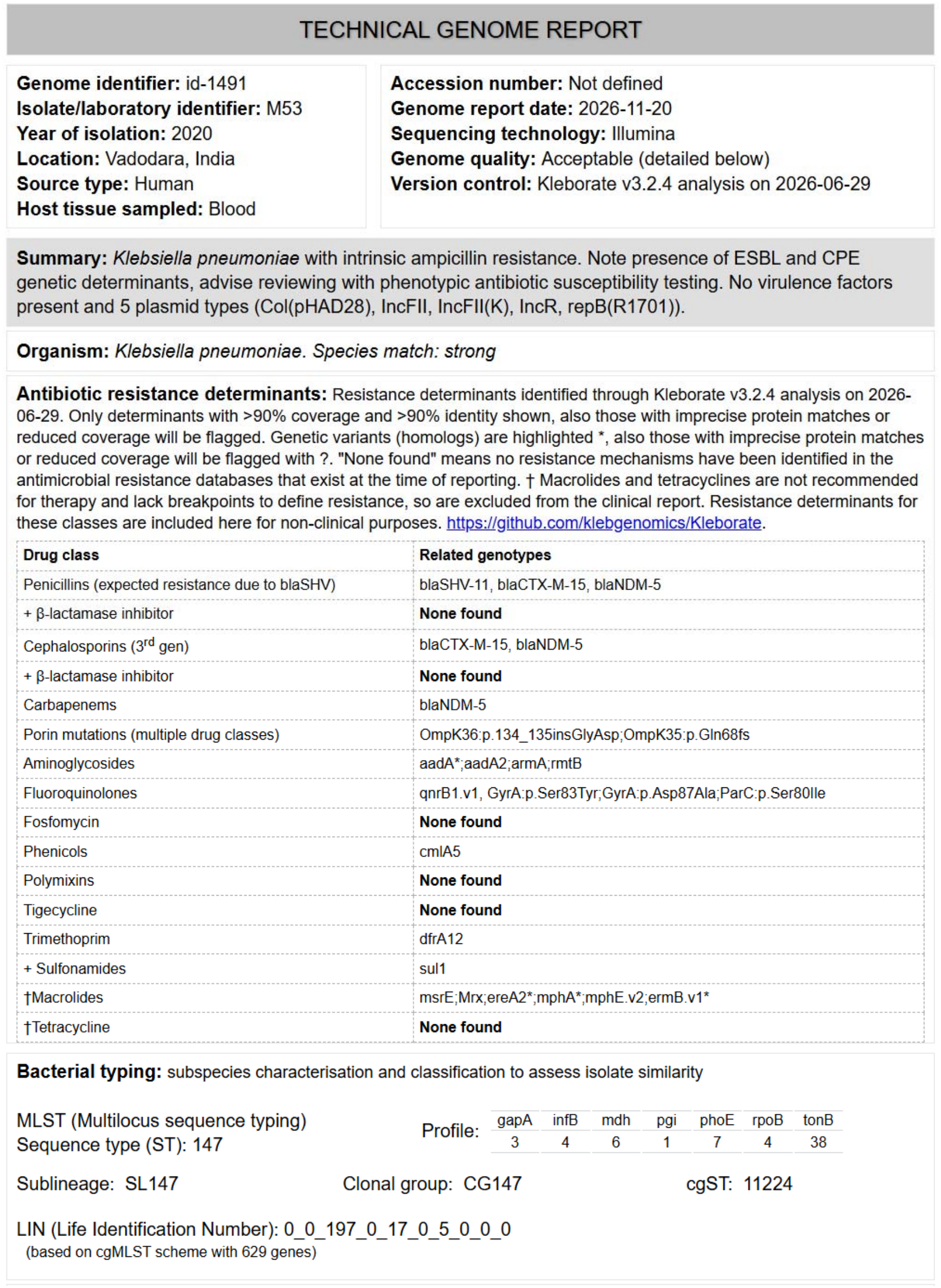
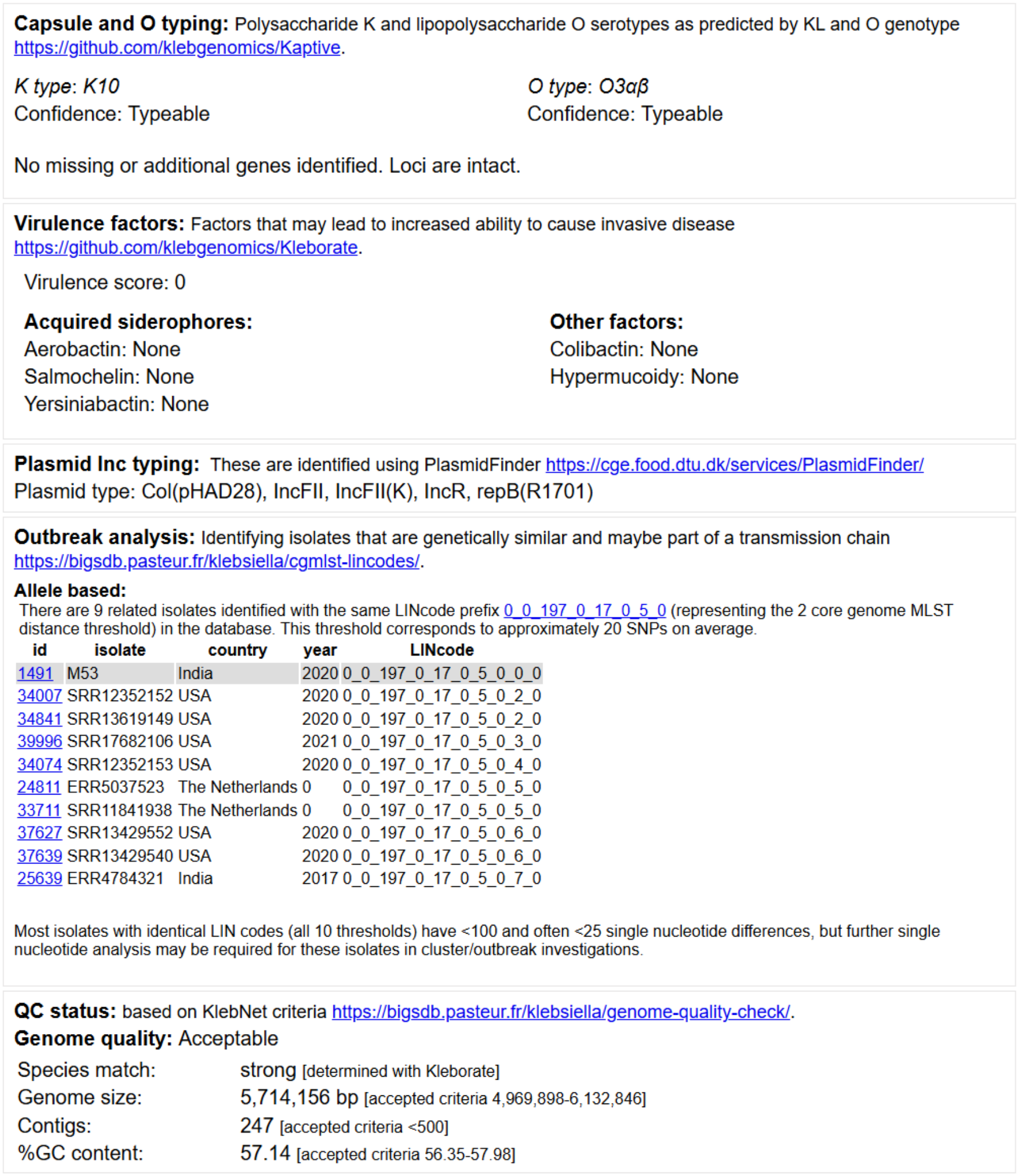
The technical genome report that includes additional information on genome quality and confidence for the data extracted, available here: https://bigsdb.pasteur.fr/cgi-bin/bigsdb/bigsdb.pl?page=info&db=pubmlst_klebsiella_isolates&id=1491

Secondly, it was decided to highlight bacterial clones of known epidemiological importance, due to either multidrug resistance or hypervirulence, that may impact either direct clinical care or infection prevention and control measures. As such, the particular genetic lineages that have been associated with these two characteristics were highlighted with a comment in the summary box, to raise awareness to users.

The report templates are used to generate both clinical and technical reports for the KpSC on BIGSdb and are available as PDF and html files. These will be available one day after the genome is uploaded to allow time for genome annotation and data extraction for populating the template. Examples of different KpSC reports are available as Supplementary data.

## Discussion

The clinical utility of microbial genome sequencing is highly dependent on the ability to communicate information extracted from the genomes effectively, and importantly with the consideration that the professionals using the information are generally not trained at handling genomic data. There remains a critical need for standardised genome reporting that is translated into a format that frontline healthcare practitioners can include in their decision-making [4]. In healthcare, multiple sources of information are used to inform clinical decisions and as such, each has to be interpreted quickly and accurately by healthcare practitioners, whether this is in a hospital or public health setting [6].

We sought to develop customisable genome reporting to provide the necessary information to different healthcare professionals, namely hospital level infectious diseases physicians, microbiologists and public health specialists. It was a deliberate choice to emulate the structure and design of microbiological results, to adopt a format familiar to these professionals. The use of white space and clear headings follow recommendations from learning in the communication of human genomic information to non-specialist audiences [6]. Similar to other types of healthcare reports (e.g. radiology, histopathology) that provide detailed and technical information, we decided it was critical to have a non-technical/lay summary with clear actionable information. This was necessary due to both the time limitations highlighted in previous studies for clinicians to review and digest reports (seconds to minutes) as well as translating the technical data into actionable information [38]. To this end, and due to the lack of genomics training and experience by our target audience, the use of graphics, including phylogenetic trees or distance matrices were not included in the report, as focus group testing on distance matrices was deemed confusing by frontline clinicians.

Resistance to antimicrobial therapy is an important consideration for most microbes that cause disease as this clearly impacts treatment choices. There has been much enthusiasm about the ability to predict antimicrobial susceptibility phenotype from genomic data, however, genotype-phenotype predictions for most bacterial pathogens are in the very early stages of being understood [36, 37, 39]. An exception is TB, for which the World Health Organization has developed a catalogue of mutations suitable to support clinical treatment decisions if detected by molecular testing [40]. Here, the “Antimicrobial resistance determinants” section of the report was carefully curated to ensure that it showed presence of genetic determinants of resistance and the specific mechanism where possible, based on those available in international AMR databases at the time of data extraction. The report specifies that this section be interpreted alongside phenotypic antimicrobial susceptibility data in order to understand any resistance phenotypes that may require a change in antimicrobial therapy, but it is not advised this section is used in isolation to make treatment decisions. At the time of writing, work is ongoing to develop this for a number of pathogens in the form of AMRrules, with ESGEM-AMR, a working group of ESGEM, the ESCMID Study Group on Epidemiological Markers to support organism-specific interpretation of AMR genotypes derived from pathogen WGS data [41]. An example of this output could be incorporated in future iterations of genome reports that reflects the predicted susceptibility and confidence limits of these predictions, as has been developed for ciprofloxacin genotype-phenotype correlations in *K. pneumoniae* [37]. The other useful interpretation of the “Antimicrobial resistance determinants” section is to identify mechanisms of resistance that may be shared between isolates in a putative outbreak, and these may be encoded on bacterial chromosomes (same species outbreaks) or via mobile genetic elements (outbreaks with different species but similar resistance patterns) [42]. The use of genomic data in infection prevention and control investigations has been well documented, but the ability to integrate such data into clinical workflows has proven to be complex [43]. The GENOTIPE network, a cross-disciplinary network in the UK, is hoping to move this forward; they identified communication of genomic data to healthcare as a key gap along with the lack of standardised genome reporting frameworks [44].

The use of high-resolution data that pathogen sequencing provides permits outbreak investigations and linkage of samples in transmission chains. In Section 2 of the clinical report (public health and Infection prevention and control), the genomic reports display hierarchical genomic typing information, highlighting genomes present in the local database that share the same genetic markers. This ranges from multilocus sequence typing (MLST) that assesses few (∼7 for most bacteria) housekeeping genes to cgMLST that uses hundreds or thousands of genes [45]. The *K. pneumoniae* cgMLST framework has been further developed to produce LIN codes, to support the identification and communication of bacterial typing data (based on cgMLST analysis) and these are listed on the reports with other isolates from the BIGSdb-Pasteur KpSC database with the same eight threshold LIN code, which can be considered very closely related (representing the two cgMLST distance threshold) [16, 46]. This can be adapted to other settings; e.g. if a country holds their own genomes in a national public health repository, the same output could be given to show all in-country genomes with the same LIN codes for easy analysis to see if they are involved in a concurrent outbreak. Alternatively, within a healthcare facility that has a genome sequence database of local strains, this section could highlight resurgence of known hospital-based strains, other isolates not yet identified as part of an outbreak across the hospital site or recrudescence of infection with the same patient (as opposed to reinfection with the same organism).

Quality assurance and reliability of clinical results to make decisions for patients is a critical part of laboratory governance in healthcare settings. The technical genome report provides a comprehensive overview of extracted data with additional information about genomic data quality metrics, bioinformatic pipelines used with version control. There was deemed to be a need for this report to serve as an ongoing reference and to be date-stamped, as it is recognised that the same genome analysed with updated bioinformatic software and databases in future may yield more/less or different information and the need to be able to account for these differences. A use case could be where a central reference laboratory sequences isolates and sends reports to other institutions (hospitals), the technical genome report could be held centrally at the sequencing laboratory and the clinical report shared externally. These processes would need to be reviewed as part of accreditation for any genomics service being developed.

These reports were devised using input from survey respondents working on many different medically important pathogens. Therefore, the resulting report contents and structure could be adapted to suit any bacterial species or indeed viral or fungal pathogens. The clinical genome report is designed to report information for individual clinical isolates, separated into Section 1: Clinical microbiology to inform about the single isolate only and most appropriate for the patient’s treating clinicians. This section could highlight that a different species is identified genomically compared to the phenotypic methods that are used to identify positive cultures in clinical microbiology laboratories, such as API strips or MALDI-TOF (Matrix-Assisted Laser Desorption/Ionization Time-of-Flight) mass spectrometry [47]. This may not directly impact patient management but may have other implications, if other similar isolates have been identified in other patients in the same locality, like a ward or care home. Further, information about capsule type, in particular for polysaccharide capsular-based vaccine-preventable diseases (*Streptococcus pneumoniae, Neisseria meningitidis* and *Haemophilus influenzae* serotype B), is useful in establishing vaccine failures and for pre- and post-implementation vaccine surveillance. Identification of certain hypervirulence traits may also be beneficial to a clinician in interpreting the severity of an infection episode and identifying potential complications that may ensue.

The limitations of this study include responder bias to the genome reporting survey, that those who completed the survey may have a particular interest in genome reporting and may not represent all views. This could have proved advantageous for this work however, as it may have selected those who recognise the current limitations of clinical genome reporting and therefore contributing to addressing this. To mitigate this, the information extracted from the respondents that was specific to designing the content of the different level reports was limited to those with both academic and clinical experience. Two of the four focus groups were based in settings with good experience of clinical genome sequencing in public health (UK and Australia), which may overestimate the genomic literacy in the wider healthcare population and so other settings where genomic data use in clinical/public health is less advanced were also tested (Uganda and South Africa). We would advise that institutions planning on integrating genome reports in their setting should perform their own local assessment of suitability and can modify language and content accordingly. The practicalities of instituting these types of reports (long multiple page, tabular, free text) into laboratory information management systems (LIMS) or the pilot and implementation into healthcare practices was not within the scope of this work, but are recognised challenges that need to be addressed in different healthcare settings [44].

## Conclusions

Communication of non-technical, information and actionable data are needed in healthcare settings to support clinical decisions. Microbial genome sequencing, bioinformatic analysis and interpretation have developed significantly over the last two decades, but the healthcare workforce that needs to use these data has not been trained effectively and so there is an urgent need to ensure this information reaches them in the most succinct way. We propose customised clinical genome reporting solutions that start to address this gap, co-developed between the genomics and healthcare communities to ensure impact, whilst continuing to develop the data standards needed in this area with global genomic epidemiology partners.

## Data Availability

A genome report plugin was developed for implementation into the BIGSdb-Pasteur platform Klebsiella database, hosted at https://bigsdb.pasteur.fr. The plugin code is open source, distributed under a GNU General Public License v3.0 and available at https://github.com/kjolley/Klebsiella_reports (https://doi.org/10.5281/zenodo.19661581).

## Acknowledgements

We are grateful to the members of the KlebNET consortium for their advice and input into this work, including input from CARD database developers. We are also grateful to the members of the focus groups at: Imperial College Healthcare NHS Trust, UK; Tygerberg Hospital, South Africa; Alfred Hospital, Australia, Ugandan Public Health Reference laboratory.

## Author contributions

Conceptualization: CMCR, SB, KEH. Data curation: CMCR. Formal analysis: CMCR. Funding acquisition: SB, KEH. Investigation: CMCR. Methodology: CMCR, KAJ, KW, SB, KEH. Project administration: CMCR. Resources: KAJ, MR-P, KW, CC. Software: KAJ, MR-P. Supervision: SB, KEH. Validation: CMCR. Visualization: KAJ, MR-P. Writing – original draft: CMCR. Writing – review & editing: CMCR, KAJ, MR-P, CC, KW, SB, KEH.

