## Supplementary data for "Communicating genomic data to microbiological and public health specialists: a customisable clinical genome report and its application to *Klebsiella pneumoniae*"

### Appendix

Examples of the clinical and technical reports for different *Klebsiella pneumoniae* species complex, demonstrating different clinically important characteristics.



| | | |
|---|---|---|
| Hypervirulent strains | | pg 2 |
| Multidrug resistant strains | | pg 10 |
| *Klebsiella pneumoniae* subsp. *ozaenae* | | pg 18 |
| *Klebsiella pneumoniae* subsp. rhinoscleromatis | | pg 22 |
| capsule null strains | | pg 26 |
| strains not showing the above characteristics | - K. pneumoniae | pg 30 |
| strains not showing the above characteristics | - K. variicola | pg 34 |
| Poor quality genome | | pg 38 |

#### HYPERVIRULENT STRAINS

https://bigsdb.pasteur.fr/cgi-bin/bigsdb/bigsdb.pl?page=info&db=pubmlst_klebsiella_isolates&id=9946

### CLINICAL GENOME REPORT

**Genome identifier:** id-9946
**Isolate/laboratory identifier:** KP_NORM_BLD_116444
**Year of isolation:** 2015
**Location:** Norway

**Source type:** Homo sapiens
**Host tissue sampled:** Blood
**Genome report date:** 2026-11-19
**Genome quality:** Acceptable

#### Section 1: Clinical microbiology

**Summary:** *Klebsiella pneumoniae* with intrinsic ampicillin resistance. SL86 is a globally recognised hypervirulent clone.

**Organism:** *Klebsiella pneumoniae*

**Bacterial typing:** subspecies characterisation and classification to assess isolate similarity
https://pubmlst.org/multilocus-sequence-typing

MLST (Multilocus sequence typing)
Sequence type (ST): 86

**Antibiotic resistance determinants:** Genetically determined resistance mechanisms have been identified. Genetic variants (homologs) are highlighted *. "None found" means no resistance mechanisms have been identified in the antimicrobial resistance databases that exist at the time of reporting. It is best practice to review these with the phenotypic antibiotic susceptibility profile. https://github.com/klebgenomics/Kleborate.

| Drug class | Related genotypes |
| --- | --- |
| Penicillins (expected resistance due to blaSHV) | blaSHV-1 |
| + β-lactamase inhibitor | **None found** |
| Cephalosporins ($3^{rd}$ gen) | **None found** |
| + β-lactamase inhibitor | **None found** |
| Carbapenems | **None found** |
| Porin mutations (multiple drug classes) | **None found** |
| Aminoglycosides | **None found** |
| Fluoroquinolones | **None found** |
| Fosfomycin | **None found** |
| Phenicols | **None found** |
| Polymixins | **None found** |
| Tigecycline | **None found** |
| Trimethoprim | **None found** |
| + Sulfonamides | **None found** |

**Capsule and O typing:** Polysaccharide K and lipopolysaccharide O serotypes as predicted by KL and O genotype
https://github.com/klebgenomics/Kaptive.

*K type*: *K2*

*O type*: *O1αβ,2α*

**Virulence factors:** Factors that may lead to increased ability to cause invasive disease
https://github.com/klebgenomics/Kleborate.

Virulence score: 3

**Acquired siderophores:**
Aerobactin: iuc 1
Salmochelin: iro 1
Yersiniabactin: None

**Other factors:**
Colibactin: None
Hypermucoidy: rmp 1; KpVP-1, rmpA2_4*-47%

### Section 2: Public health and Infection prevention and control

**Summary:** *Klebsiella pneumoniae* related to other isolates. SL86 is a globally recognised hypervirulent clone.

**Bacterial typing:** subspecies characterisation and classification to assess isolate similarity
https://pubmlst.org/multilocus-sequence-typing

MLST (Multilocus sequence typing)
Sequence type (ST): 86

Sublineage: SL86    Clonal group: CG86    cgST: 14774

LIN (Life Identification Number): 0_0_395_0_10_0_0_0_0_0
(based on cgMLST scheme with 629 genes)

**Plasmid Inc typing:** Plasmid replicons that are extracted from short sequence read data may be less reliable than from long read data https://cge.food.dtu.dk/services/PlasmidFinder/
Plasmid type: IncHI1B(pNDM-MAR), repB

**Outbreak analysis:** Identifying isolates that are genetically similar and maybe part of a transmission chain https://bigsdb.pasteur.fr/klebsiella/cgmlst-lincodes/.

**Allele based:**
There are 4 related isolates identified with the same LINcode prefix 0_0_395_0_10_0_0_0 (representing the 2 core genome MLST distance threshold) in the database.

| id | isolate | country | year | LINcode |
| --- | --- | --- | --- | --- |
| 9946 | KP_NORM_BLD_116444 | Norway | 2015 | 0_0_395_0_10_0_0_0_0_0 |
| 15530 | 3-79 | China | 2017 | 0_0_395_0_10_0_0_0_0_0 |
| 17281 | KP_NORM_URN_109057 | Norway | 2015 | 0_0_395_0_10_0_0_0_0_0 |
| 52169 | GCA_004312645.1 | Japan | 0 | 0_0_395_0_10_0_0_0_0_0 |
| 25003 | DRR281036 | Japan | 2018 | 0_0_395_0_10_0_0_0_1_0 |

Most isolates with identical LIN codes (all 10 thresholds) have <100 and often <25 single nucleotide differences, but further single nucleotide analysis may be required for these isolates in cluster/outbreak investigations.

### TECHNICAL GENOME REPORT

**Genome identifier:** id-9946
**Isolate/laboratory identifier:** KP_NORM_BLD_116444
**Year of isolation:** 2015
**Location:** Norway
**Source type:** Homo sapiens
**Host tissue sampled:** Blood

**Accession number:** Not defined
**Genome report date:** 2026-11-19
**Sequencing technology:** Illumina
**Genome quality:** Acceptable (detailed below)
**Version control:** Kleborate v3.2.4 analysis on 2026-11-19

**Summary:** *Klebsiella pneumoniae* with intrinsic ampicillin resistance. Two virulence factors present (aerobactin and salmochelin) and 2 plasmid types (IncHI1B(pNDM-MAR), repB).

**Organism:** *Klebsiella pneumoniae. Species match: strong*

**Antibiotic resistance determinants:** Resistance determinants identified through Kleborate v3.2.4 analysis on 2026-11-19. Only determinants with >90% coverage and >90% identity shown, also those with imprecise protein matches or reduced coverage will be flagged. Genetic variants (homologs) are highlighted *, also those with imprecise protein matches or reduced coverage will be flagged with ?. "None found" means no resistance mechanisms have been identified in the antimicrobial resistance databases that exist at the time of reporting. † Macrolides and tetracyclines are not recommended for therapy and lack breakpoints to define resistance, so are excluded from the clinical report. Resistance determinants for these classes are included here for non-clinical purposes. https://github.com/klebgenomics/Kleborate.

| Drug class | Related genotypes |
| --- | --- |
| Penicillins (expected resistance due to blaSHV) | blaSHV-1 |
| + β-lactamase inhibitor | **None found** |
| Cephalosporins ($3^{rd}$ gen) | **None found** |
| + β-lactamase inhibitor | **None found** |
| Carbapenems | **None found** |
| Porin mutations (multiple drug classes) | **None found** |
| Aminoglycosides | **None found** |
| Fluoroquinolones | **None found** |
| Fosfomycin | **None found** |
| Phenicols | **None found** |
| Polymixins | **None found** |
| Tigecycline | **None found** |
| Trimethoprim | **None found** |
| + Sulfonamides | **None found** |
| †Macrolides | **None found** |
| †Tetracycline | **None found** |

**Bacterial typing:** subspecies characterisation and classification to assess isolate similarity

MLST (Multilocus sequence typing)
Sequence type (ST): 86

Profile:

| gapA | infB | mdh | pgi | phoE | rpoB | tonB |
| --- | --- | --- | --- | --- | --- | --- |
| 9 | 4 | 2 | 1 | 1 | 1 | 27 |

Sublineage: SL86

Clonal group: CG86

cgST: 14774

LIN (Life Identification Number): 0_0_395_0_10_0_0_0_0_0
(based on cgMLST scheme with 629 genes)

**Bacterial typing:** subspecies characterisation and classification to assess isolate similarity

MLST (Multilocus sequence typing)
Sequence type (ST): 86

Profile:

| gapA | infB | mdh | pgi | phoE | rpoB | tonB |
|---|---|---|---|---|---|---|
| 9 | 4 | 2 | 1 | 1 | 1 | 27 |

Sublineage: SL86

Clonal group: CG86

cgST: 14774

LIN (Life Identification Number): 0_0_395_0_10_0_0_0_0_0
(based on cgMLST scheme with 629 genes)

**Capsule and O typing:** Polysaccharide K and lipopolysaccharide O serotypes as predicted by KL and O genotype https://github.com/klebgenomics/Kaptive.

*K type*: *K2*
Confidence: Typeable

*O type*: *O1αβ,2α*
Confidence: Typeable

No missing or additional genes identified. Loci are intact.

**Virulence factors:** Factors that may lead to increased ability to cause invasive disease https://github.com/klebgenomics/Kleborate.

Virulence score: 3

**Acquired siderophores:**
Aerobactin: iuc 1
Salmochelin: iro 1
Yersiniabactin: None

**Other factors:**
Colibactin: None
Hypermucoidy: rmp 1; KpVP-1, rmpA2_4*-47%

**Plasmid Inc typing:** These are identified using PlasmidFinder https://cge.food.dtu.dk/services/PlasmidFinder/
Plasmid type: IncHI1B(pNDM-MAR), repB

**Outbreak analysis:** Identifying isolates that are genetically similar and maybe part of a transmission chain https://bigsdb.pasteur.fr/klebsiella/cgmlst-lincodes/.

**Allele based:**
There are 4 related isolates identified with the same LINcode prefix 0_0_395_0_10_0_0_0 (representing the 2 core genome MLST distance threshold) in the database.

| id | isolate | country | year | LINcode |
|---|---|---|---|---|
| 9946 | KP_NORM_BLD_116444 | Norway | 2015 | 0_0_395_0_10_0_0_0_0_0 |
| 15530 | 3-79 | China | 2017 | 0_0_395_0_10_0_0_0_0_0 |
| 17281 | KP_NORM_URN_109057 | Norway | 2015 | 0_0_395_0_10_0_0_0_0_0 |
| 52169 | GCA_004312645.1 | Japan | 0 | 0_0_395_0_10_0_0_0_0_0 |
| 25003 | DRR281036 | Japan | 2018 | 0_0_395_0_10_0_0_0_1_0 |

Most isolates with identical LIN codes (all 10 thresholds) have <100 and often <25 single nucleotide differences, but further single nucleotide analysis may be required for these isolates in cluster/outbreak investigations.

**QC status:** based on KlebNet criteria https://bigsdb.pasteur.fr/klebsiella/genome-quality-check/.
**Genome quality:** Acceptable

| | |
|---|---|
| Species match: | strong [determined with Kleborate] |
| Genome size: | 5,363,785 bp [accepted criteria 4,969,898-6,132,846] |
| Contigs: | 69 [accepted criteria <500] |
| %GC content: | 57.31 [accepted criteria 56.35-57.98] |

https://bigsdb.pasteur.fr/cgi-bin/bigsdb/bigsdb.pl?page=info&db=pubmlst_klebsiella_isolates&id=1517

### CLINICAL GENOME REPORT

**Genome identifier:** id-1517
**Isolate/laboratory identifier:** SA12
**Year of isolation:** 2008
**Location:** Paris, France

**Source type:** Human
**Host tissue sampled:** Liver pus
**Genome report date:** 2026-11-19
**Genome quality:** Acceptable

#### Section 1: Clinical microbiology

**Summary:** *Klebsiella pneumoniae* with intrinsic ampicillin resistance. SL23 is a globally recognised hypervirulent clone.

**Organism:** *Klebsiella pneumoniae*

**Bacterial typing:** subspecies characterisation and classification to assess isolate similarity
https://pubmlst.org/multilocus-sequence-typing

MLST (Multilocus sequence typing)
Sequence type (ST): 23

**Antibiotic resistance determinants:** Genetically determined resistance mechanisms have been identified. Genetic variants (homologs) are highlighted *. "None found" means no resistance mechanisms have been identified in the antimicrobial resistance databases that exist at the time of reporting. It is best practice to review these with the phenotypic antibiotic susceptibility profile. https://github.com/klebgenomics/Kleborate.

| Drug class | Related genotypes |
| --- | --- |
| Penicillins (expected resistance due to blaSHV) | blaSHV-11 |
| + β-lactamase inhibitor | **None found** |
| Cephalosporins ($3^{rd}$ gen) | **None found** |
| + β-lactamase inhibitor | **None found** |
| Carbapenems | **None found** |
| Porin mutations (multiple drug classes) | **None found** |
| Aminoglycosides | **None found** |
| Fluoroquinolones | **None found** |
| Fosfomycin | **None found** |
| Phenicols | **None found** |
| Polymixins | **None found** |
| Tigecycline | **None found** |
| Trimethoprim | **None found** |
| + Sulfonamides | **None found** |

**Capsule and O typing:** Polysaccharide K and lipopolysaccharide O serotypes as predicted by KL and O genotype
https://github.com/klebgenomics/Kaptive.

*K type*: *K1*

*O type*: *O1αβ,2β*

**Virulence factors:** Factors that may lead to increased ability to cause invasive disease
https://github.com/klebgenomics/Kleborate.

Virulence score: 5

**Acquired siderophores:**
Aerobactin: iuc 1
Salmochelin: iro 1
Yersiniabactin: ybt 1; ICEKp10

**Other factors:**
Colibactin: clb 2
Hypermucoidy: rmp 1; KpVP-1

### Section 2: Public health and Infection prevention and control

**Summary:** *Klebsiella pneumoniae* not known to be related to other isolates. SL23 is a globally recognised hypervirulent clone.

**Bacterial typing:** subspecies characterisation and classification to assess isolate similarity https://pubmlst.org/multilocus-sequence-typing

MLST (Multilocus sequence typing)
Sequence type (ST): 23

Sublineage: SL23    Clonal group: CG23    cgST: 9694

LIN (Life Identification Number): 0_0_429_0_60_0_0_0_0_0
(based on cgMLST scheme with 629 genes)

**Plasmid Inc typing:** Plasmid replicons that are extracted from short sequence read data may be less reliable than from long read data https://cge.food.dtu.dk/services/PlasmidFinder/
Plasmid type: Col(pHAD28), IncHI1B(pNDM-MAR), repB

**Outbreak analysis:** Identifying isolates that are genetically similar and maybe part of a transmission chain https://bigsdb.pasteur.fr/klebsiella/cgmlst-lincodes/.

**Allele based:**
There are 0 related isolates identified with the same LINcode prefix 0_0_429_0_60_0_0_0 (representing the 2 core genome MLST distance threshold) in the database.

### TECHNICAL GENOME REPORT

**Genome identifier:** id-1517
**Isolate/laboratory identifier:** SA12
**Year of isolation:** 2008
**Location:** Paris, France
**Source type:** Human
**Host tissue sampled:** Liver pus

**Accession number:** Not defined
**Genome report date:** 2026-11-19
**Sequencing technology:** Illumina
**Genome quality:** Acceptable (detailed below)
**Version control:** Kleborate v3.2.4 analysis on 2026-08-07

**Summary:** *Klebsiella pneumoniae* with intrinsic ampicillin resistance. Four virulence factors present (aerobactin, colibactin, salmochelin and yersiniabactin) and 3 plasmid types (Col(pHAD28), IncHI1B(pNDM-MAR), repB).

**Organism:** *Klebsiella pneumoniae. Species match: strong*

**Antibiotic resistance determinants:** Resistance determinants identified through Kleborate v3.2.4 analysis on 2026-08-07. Only determinants with >90% coverage and >90% identity shown, also those with imprecise protein matches or reduced coverage will be flagged. Genetic variants (homologs) are highlighted *, also those with imprecise protein matches or reduced coverage will be flagged with ?. "None found" means no resistance mechanisms have been identified in the antimicrobial resistance databases that exist at the time of reporting. † Macrolides and tetracyclines are not recommended for therapy and lack breakpoints to define resistance, so are excluded from the clinical report. Resistance determinants for these classes are included here for non-clinical purposes. https://github.com/klebgenomics/Kleborate.

| Drug class | Related genotypes |
| --- | --- |
| Penicillins (expected resistance due to blaSHV) | blaSHV-11 |
| + β-lactamase inhibitor | **None found** |
| Cephalosporins ($3^{rd}$ gen) | **None found** |
| + β-lactamase inhibitor | **None found** |
| Carbapenems | **None found** |
| Porin mutations (multiple drug classes) | **None found** |
| Aminoglycosides | **None found** |
| Fluoroquinolones | **None found** |
| Fosfomycin | **None found** |
| Phenicols | **None found** |
| Polymixins | **None found** |
| Tigecycline | **None found** |
| Trimethoprim | **None found** |
| + Sulfonamides | **None found** |
| †Macrolides | **None found** |
| †Tetracycline | **None found** |

**Bacterial typing:** subspecies characterisation and classification to assess isolate similarity

MLST (Multilocus sequence typing)
Sequence type (ST): 23

Profile:

| gapA | infB | mdh | pgi | phoE | rpoB | tonB |
| --- | --- | --- | --- | --- | --- | --- |
| 2 | 1 | 1 | 1 | 9 | 4 | 12 |

Sublineage: SL23

Clonal group: CG23

cgST: 9694

LIN (Life Identification Number): 0_0_429_0_60_0_0_0_0_0
(based on cgMLST scheme with 629 genes)

**Capsule and O typing:** Polysaccharide K and lipopolysaccharide O serotypes as predicted by KL and O genotype https://github.com/klebgenomics/Kaptive.

| | |
|---|---|
| *K type*: *K1* | *O type*: *O1αβ,2β* |
| Confidence: Typeable | Confidence: Typeable |

No missing or additional genes identified. Loci are intact.

**Virulence factors:** Factors that may lead to increased ability to cause invasive disease https://github.com/klebgenomics/Kleborate.

Virulence score: 5

**Acquired siderophores:**
Aerobactin: iuc 1
Salmochelin: iro 1
Yersiniabactin: ybt 1; ICEKp10

**Other factors:**
Colibactin: clb 2
Hypermucoidy: rmp 1; KpVP-1

**Plasmid Inc typing:** These are identified using PlasmidFinder https://cge.food.dtu.dk/services/PlasmidFinder/
Plasmid type: Col(pHAD28), IncHI1B(pNDM-MAR), repB

**Outbreak analysis:** Identifying isolates that are genetically similar and maybe part of a transmission chain https://bigsdb.pasteur.fr/klebsiella/cgmlst-lincodes/.

**Allele based:**
There are 0 related isolates identified with the same LINcode prefix 0_0_429_0_60_0_0_0 (representing the 2 core genome MLST distance threshold) in the database.

**QC status:** based on KlebNet criteria https://bigsdb.pasteur.fr/klebsiella/genome-quality-check/.
**Genome quality:** Acceptable

| | |
|---|---|
| Species match: | strong [determined with Kleborate] |
| Genome size: | 5,531,648 bp [accepted criteria 4,969,898-6,132,846] |
| Contigs: | 454 [accepted criteria <500] |
| %GC content: | 57.23 [accepted criteria 56.35-57.98] |

#### MULTIDRUG RESISTANT STRAINS

https://bigsdb.pasteur.fr/cgi-bin/bigsdb/bigsdb.pl?page=info&db=pubmlst_klebsiella_isolates&id=1711

### CLINICAL GENOME REPORT

**Genome identifier:** id-1711
**Isolate/laboratory identifier:** JM45
**Year of isolation:** 2010
**Location:** Hangzhou, China

**Source type:** Human
**Host tissue sampled:** Blood
**Accession number:** NC_022078, NC_022082, NC_022083
**Genome report date:** 2026-11-19
**Genome quality:** Acceptable

#### Section 1: Clinical microbiology

**Summary:** *Klebsiella pneumoniae* with intrinsic ampicillin resistance. Note presence of ESBL and CPE genetic determinants, advise reviewing with phenotypic antibiotic susceptibility testing. SL258 has been identified as a high risk multidrug resistant *K. pneumoniae* clone.

**Organism:** *Klebsiella pneumoniae*

**Bacterial typing:** subspecies characterisation and classification to assess isolate similarity
https://pubmlst.org/multilocus-sequence-typing

MLST (Multilocus sequence typing)
Sequence type (ST): 11

**Antibiotic resistance determinants:** Genetically determined resistance mechanisms have been identified. Genetic variants (homologs) are highlighted *. "None found" means no resistance mechanisms have been identified in the antimicrobial resistance databases that exist at the time of reporting. It is best practice to review these with the phenotypic antibiotic susceptibility profile. https://github.com/klebgenomics/Kleborate.

| Drug class | Related genotypes |
| --- | --- |
| Penicillins (expected resistance due to blaSHV) | blaSHV-11, blaVEB-3;CTX-M-24, blaKPC-2 |
| + β-lactamase inhibitor | **None found** |
| Cephalosporins ($3^{rd}$ gen) | blaVEB-3;CTX-M-24, blaKPC-2 |
| + β-lactamase inhibitor | **None found** |
| Carbapenems | blaKPC-2 |
| Porin mutations (multiple drug classes) | **None found** |
| Aminoglycosides | aph3-Ia.v1;aadA2;rmtB |
| Fluoroquinolones | GyrA:p.Ser83Ile;ParC:p.Ser80Ile |
| Fosfomycin | **None found** |
| Phenicols | catA1 |
| Polymixins | **None found** |
| Tigecycline | **None found** |
| Trimethoprim | dfrA12 |
| + Sulfonamides | sul1 |

**Capsule and O typing:** Polysaccharide K and lipopolysaccharide O serotypes as predicted by KL and O genotype
https://github.com/klebgenomics/Kaptive.

*K type*: *Capsule null*

*O type*: *O3γ*

**Virulence factors:** Factors that may lead to increased ability to cause invasive disease
https://github.com/klebgenomics/Kleborate.

Virulence score: 0

**Acquired siderophores:**
Aerobactin: None
Salmochelin: None
Yersiniabactin: None

**Other factors:**
Colibactin: None
Hypermucoidy: None

### Section 2: Public health and Infection prevention and control

**Summary:** *Klebsiella pneumoniae* related to other isolates. SL258 has been identified as a high risk multidrug resistant *K. pneumoniae* clone.

**Bacterial typing:** subspecies characterisation and classification to assess isolate similarity
https://pubmlst.org/multilocus-sequence-typing

MLST (Multilocus sequence typing)
Sequence type (ST): 11

Sublineage: SL258    Clonal group: CG340    cgST: 2892

LIN (Life Identification Number): 0_0_105_0_3_0_9_0_0_0
(based on cgMLST scheme with 629 genes)

**Plasmid Inc typing:** Plasmid replicons that are extracted from short sequence read data may be less reliable than from long read data https://cge.food.dtu.dk/services/PlasmidFinder/
Plasmid type: ColRNAI, IncFIB(K), IncFII(K), IncR

**Outbreak analysis:** Identifying isolates that are genetically similar and maybe part of a transmission chain https://bigsdb.pasteur.fr/klebsiella/cgmlst-lincodes/.

**Allele based:**
There is 1 related isolate identified with the same LINcode prefix 0_0_105_0_3_0_9_0 (representing the 2 core genome MLST distance threshold) in the database.

| id | isolate | country | year | LINcode |
| --- | --- | --- | --- | --- |
| 1711 | JM45 | China | 2010 | 0_0_105_0_3_0_9_0_0_0 |
| 50219 | GCA_000445405.1 | Unknown | 0 | 0_0_105_0_3_0_9_0_0_0 |

Most isolates with identical LIN codes (all 10 thresholds) have <100 and often <25 single nucleotide differences, but further single nucleotide analysis may be required for these isolates in cluster/outbreak investigations.

### TECHNICAL GENOME REPORT

**Genome identifier:** id-1711
**Isolate/laboratory identifier:** JM45
**Year of isolation:** 2010
**Location:** Hangzhou, China
**Source type:** Human
**Host tissue sampled:** Blood

**Accession number:** NC_022078, NC_022082, NC_022083
**Genome report date:** 2026-11-19
**Sequencing technology:** 454
**Genome quality:** Acceptable (detailed below)
**Version control:** Kleborate v3.2.4 analysis on 2026-11-19

**Summary:** *Klebsiella pneumoniae* with intrinsic ampicillin resistance. Note presence of ESBL and CPE genetic determinants, advise reviewing with phenotypic antibiotic susceptibility testing. No virulence factors present and 4 plasmid types (ColRNAI, IncFIB(K), IncFII(K), IncR).

**Organism:** *Klebsiella pneumoniae. Species match: strong*

**Antibiotic resistance determinants:** Resistance determinants identified through Kleborate v3.2.4 analysis on 2026-11-19. Only determinants with >90% coverage and >90% identity shown, also those with imprecise protein matches or reduced coverage will be flagged. Genetic variants (homologs) are highlighted *, also those with imprecise protein matches or reduced coverage will be flagged with ?. "None found" means no resistance mechanisms have been identified in the antimicrobial resistance databases that exist at the time of reporting. † Macrolides and tetracyclines are not recommended for therapy and lack breakpoints to define resistance, so are excluded from the clinical report. Resistance determinants for these classes are included here for non-clinical purposes. https://github.com/klebgenomics/Kleborate.

| Drug class | Related genotypes |
| --- | --- |
| Penicillins (expected resistance due to blaSHV) | blaSHV-11, blaVEB-3;CTX-M-24, blaKPC-2 |
| + β-lactamase inhibitor | **None found** |
| Cephalosporins ($3^{rd}$ gen) | blaVEB-3;CTX-M-24, blaKPC-2 |
| + β-lactamase inhibitor | **None found** |
| Carbapenems | blaKPC-2 |
| Porin mutations (multiple drug classes) | **None found** |
| Aminoglycosides | aph3-Ia.v1;aadA2;rmtB |
| Fluoroquinolones | GyrA:p.Ser83Ile;ParC:p.Ser80Ile |
| Fosfomycin | **None found** |
| Phenicols | catA1 |
| Polymixins | **None found** |
| Tigecycline | **None found** |
| Trimethoprim | dfrA12 |
| + Sulfonamides | sul1 |
| †Macrolides | Mrx;mphA |
| †Tetracycline | tet(A).v1;tet(G).v1 |

**Bacterial typing:** subspecies characterisation and classification to assess isolate similarity

MLST (Multilocus sequence typing)
Sequence type (ST): 11

Profile:

| gapA | infB | mdh | pgi | phoE | rpoB | tonB |
| --- | --- | --- | --- | --- | --- | --- |
| 3 | 3 | 1 | 1 | 1 | 1 | 4 |

Sublineage: SL258

Clonal group: CG340

cgST: 2892

LIN (Life Identification Number): 0_0_105_0_3_0_9_0_0_0
(based on cgMLST scheme with 629 genes)

https://bigsdb.pasteur.fr/cgi-bin/bigsdb/bigsdb.pl?db=pubmlst_klebsiella_isolates&page=plugin&name=Reports&isolate_id=1711&report=1&format=html

**Capsule and O typing:** Polysaccharide K and lipopolysaccharide O serotypes as predicted by KL and O genotype https://github.com/klebgenomics/Kaptive.

*K type*: *Capsule null*
Confidence: Typeable
Problems: !

*O type*: *O3γ*
Confidence: Typeable

**Problems key:**

- `?` = the locus was in multiple pieces, possibly due to a poor match or discontiguous assembly. The number of pieces is indicated by the integer directly following the ? symbol.
- `-` = genes expected in the locus were not found.
- `+` = extra genes were found in the locus.
- `*` = one or more expected genes was found but with translated identity below the minimum threshold.
- `!` = one or more genes was found but truncated.

**Virulence factors:** Factors that may lead to increased ability to cause invasive disease https://github.com/klebgenomics/Kleborate.

Virulence score: 0

**Acquired siderophores:**
Aerobactin: None
Salmochelin: None
Yersiniabactin: None

**Other factors:**
Colibactin: None
Hypermucoidy: None

**Plasmid Inc typing:** These are identified using PlasmidFinder https://cge.food.dtu.dk/services/PlasmidFinder/
Plasmid type: ColRNAI, IncFIB(K), IncFII(K), IncR

**Outbreak analysis:** Identifying isolates that are genetically similar and maybe part of a transmission chain https://bigsdb.pasteur.fr/klebsiella/cgmlst-lincodes/.

**Allele based:**
There is 1 related isolate identified with the same LINcode prefix 0_0_105_0_3_0_9_0 (representing the 2 core genome MLST distance threshold) in the database.

| id | isolate | country | year | LINcode |
| --- | --- | --- | --- | --- |
| 1711 | JM45 | China | 2010 | 0_0_105_0_3_0_9_0_0_0 |
| 50219 | GCA_000445405.1 | Unknown | 0 | 0_0_105_0_3_0_9_0_0_0 |

Most isolates with identical LIN codes (all 10 thresholds) have <100 and often <25 single nucleotide differences, but further single nucleotide analysis may be required for these isolates in cluster/outbreak investigations.

**QC status:** based on KlebNet criteria https://bigsdb.pasteur.fr/klebsiella/genome-quality-check/.
**Genome quality:** Acceptable

| | |
| --- | --- |
| Species match: | strong [determined with Kleborate] |
| Genome size: | 5,603,174 bp [accepted criteria 4,969,898-6,132,846] |
| Contigs: | 3 [accepted criteria <500] |
| %GC content: | 57.27 [accepted criteria 56.35-57.98] |

https://bigsdb.pasteur.fr/cgi-bin/bigsdb/bigsdb.pl?page=info&db=pubmlst_klebsiella_isolates&id=15979

### CLINICAL GENOME REPORT

**Genome identifier:** id-15979
**Isolate/laboratory identifier:** B20122
**Year of isolation:** 2020
**Location:** Ireland

**Source type:** Environment
**Host tissue sampled:** Seawater
**Genome report date:** 2026-11-19
**Genome quality:** Acceptable

#### Section 1: Clinical microbiology

**Summary:** *Klebsiella pneumoniae* with intrinsic ampicillin resistance. Note presence of CPE genetic determinants, advise reviewing with phenotypic antibiotic susceptibility testing. SL17/CG17 has been identified as a high risk multidrug resistant *K. pneumoniae* clone.

**Organism:** *Klebsiella pneumoniae*

**Bacterial typing:** subspecies characterisation and classification to assess isolate similarity
https://pubmlst.org/multilocus-sequence-typing

MLST (Multilocus sequence typing)
Sequence type (ST): 17

**Antibiotic resistance determinants:** Genetically determined resistance mechanisms have been identified. Genetic variants (homologs) are highlighted *. "None found" means no resistance mechanisms have been identified in the antimicrobial resistance databases that exist at the time of reporting. It is best practice to review these with the phenotypic antibiotic susceptibility profile. https://github.com/klebgenomics/Kleborate.

| Drug class | Related genotypes |
| --- | --- |
| Penicillins (expected resistance due to blaSHV) | blaSHV-11, blaOXA-48 |
| + β-lactamase inhibitor | **None found** |
| Cephalosporins ($3^{rd}$ gen) | blaOXA-48 |
| + β-lactamase inhibitor | **None found** |
| Carbapenems | blaOXA-48 |
| Porin mutations (multiple drug classes) | **None found** |
| Aminoglycosides | **None found** |
| Fluoroquinolones | **None found** |
| Fosfomycin | **None found** |
| Phenicols | **None found** |
| Polymixins | **None found** |
| Tigecycline | **None found** |
| Trimethoprim | **None found** |
| + Sulfonamides | **None found** |

**Capsule and O typing:** Polysaccharide K and lipopolysaccharide O serotypes as predicted by KL and O genotype
https://github.com/klebgenomics/Kaptive.

*K type*: *K25*

*O type*: *O5*

**Virulence factors:** Factors that may lead to increased ability to cause invasive disease
https://github.com/klebgenomics/Kleborate.

Virulence score: 0

**Acquired siderophores:**
Aerobactin: None
Salmochelin: None
Yersiniabactin: None

**Other factors:**
Colibactin: None
Hypermucoidy: None

### Section 2: Public health and Infection prevention and control

**Summary:** *Klebsiella pneumoniae* related to other isolates. SL17/CG17 has been identified as a high risk multidrug resistant *K. pneumoniae* clone.

**Bacterial typing:** subspecies characterisation and classification to assess isolate similarity
https://pubmlst.org/multilocus-sequence-typing

MLST (Multilocus sequence typing)
Sequence type (ST): 17

Sublineage: SL17    Clonal group: CG17    cgST: 11665

LIN (Life Identification Number): 0_0_22_24_22_1_0_0_0_0
(based on cgMLST scheme with 629 genes)

**Plasmid Inc typing:** Plasmid replicons that are extracted from short sequence read data may be less reliable than from long read data https://cge.food.dtu.dk/services/PlasmidFinder/
Plasmid type: IncFIB(K)(pCAV1099-114), IncL, IncR, RepB, repFIB

**Outbreak analysis:** Identifying isolates that are genetically similar and maybe part of a transmission chain https://bigsdb.pasteur.fr/klebsiella/cgmlst-lincodes/.

**Allele based:**
There are 2 related isolates identified with the same LINcode prefix 0_0_22_24_22_1_0_0 (representing the 2 core genome MLST distance threshold) in the database.

| id | isolate | country | year | LINcode |
| --- | --- | --- | --- | --- |
| 15959 | B20121 | Ireland | 2020 | 0_0_22_24_22_1_0_0_0_0 |
| 15979 | B20122 | Ireland | 2020 | 0_0_22_24_22_1_0_0_0_0 |
| 16005 | B20134 | Ireland | 2020 | 0_0_22_24_22_1_0_0_0_0 |

Most isolates with identical LIN codes (all 10 thresholds) have <100 and often <25 single nucleotide differences, but further single nucleotide analysis may be required for these isolates in cluster/outbreak investigations.

### TECHNICAL GENOME REPORT

**Genome identifier:** id-15979
**Isolate/laboratory identifier:** B20122
**Year of isolation:** 2020
**Location:** Ireland
**Source type:** Environment
**Host tissue sampled:** Seawater

**Accession number:** Not defined
**Genome report date:** 2026-11-19
**Sequencing technology:** Illumina
**Genome quality:** Acceptable (detailed below)
**Version control:** Kleborate v3.2.4 analysis on 2026-04-01

**Summary:** *Klebsiella pneumoniae* with intrinsic ampicillin resistance. Note presence of CPE genetic determinants, advise reviewing with phenotypic antibiotic susceptibility testing. No virulence factors present and 5 plasmid types (IncFIB(K)(pCAV1099-114), IncL, IncR, RepB, repFIB).

**Organism:** *Klebsiella pneumoniae. Species match: strong*

**Antibiotic resistance determinants:** Resistance determinants identified through Kleborate v3.2.4 analysis on 2026-04-01. Only determinants with >90% coverage and >90% identity shown, also those with imprecise protein matches or reduced coverage will be flagged. Genetic variants (homologs) are highlighted *, also those with imprecise protein matches or reduced coverage will be flagged with ?. "None found" means no resistance mechanisms have been identified in the antimicrobial resistance databases that exist at the time of reporting. † Macrolides and tetracyclines are not recommended for therapy and lack breakpoints to define resistance, so are excluded from the clinical report. Resistance determinants for these classes are included here for non-clinical purposes. https://github.com/klebgenomics/Kleborate.

| Drug class | Related genotypes |
| --- | --- |
| Penicillins (expected resistance due to blaSHV) | blaSHV-11, blaOXA-48 |
| + β-lactamase inhibitor | **None found** |
| Cephalosporins ($3^{rd}$ gen) | blaOXA-48 |
| + β-lactamase inhibitor | **None found** |
| Carbapenems | blaOXA-48 |
| Porin mutations (multiple drug classes) | **None found** |
| Aminoglycosides | **None found** |
| Fluoroquinolones | **None found** |
| Fosfomycin | **None found** |
| Phenicols | **None found** |
| Polymixins | **None found** |
| Tigecycline | **None found** |
| Trimethoprim | **None found** |
| + Sulfonamides | **None found** |
| †Macrolides | **None found** |
| †Tetracycline | **None found** |

**Bacterial typing:** subspecies characterisation and classification to assess isolate similarity

MLST (Multilocus sequence typing)
Sequence type (ST): 17

Profile:

| gapA | infB | mdh | pgi | phoE | rpoB | tonB |
| --- | --- | --- | --- | --- | --- | --- |
| 2 | 1 | 1 | 1 | 4 | 4 | 4 |

Sublineage: SL17

Clonal group: CG17

cgST: 11665

LIN (Life Identification Number): 0_0_22_24_22_1_0_0_0_0
(based on cgMLST scheme with 629 genes)

**Capsule and O typing:** Polysaccharide K and lipopolysaccharide O serotypes as predicted by KL and O genotype https://github.com/klebgenomics/Kaptive.

*K type*: *K25*
Confidence: Typeable
Problems: !

*O type*: *O5*
Confidence: Typeable

**Problems key:**

- `?` = the locus was in multiple pieces, possibly due to a poor match or discontiguous assembly. The number of pieces is indicated by the integer directly following the ? symbol.
- `-` = genes expected in the locus were not found.
- `+` = extra genes were found in the locus.
- `*` = one or more expected genes was found but with translated identity below the minimum threshold.
- `!` = one or more genes was found but truncated.

**Virulence factors:** Factors that may lead to increased ability to cause invasive disease https://github.com/klebgenomics/Kleborate.

Virulence score: 0

**Acquired siderophores:**
Aerobactin: None
Salmochelin: None
Yersiniabactin: None

**Other factors:**
Colibactin: None
Hypermucoidy: None

**Plasmid Inc typing:** These are identified using PlasmidFinder https://cge.food.dtu.dk/services/PlasmidFinder/
Plasmid type: IncFIB(K)(pCAV1099-114), IncL, IncR, RepB, repFIB

**Outbreak analysis:** Identifying isolates that are genetically similar and maybe part of a transmission chain https://bigsdb.pasteur.fr/klebsiella/cgmlst-lincodes/.

**Allele based:**
There are 2 related isolates identified with the same LINcode prefix 0_0_22_24_22_1_0_0 (representing the 2 core genome MLST distance threshold) in the database.

| id | isolate | country | year | LINcode |
|---|---|---|---|---|
| 15959 | B20121 | Ireland | 2020 | 0_0_22_24_22_1_0_0_0_0 |
| 15979 | B20122 | Ireland | 2020 | 0_0_22_24_22_1_0_0_0_0 |
| 16005 | B20134 | Ireland | 2020 | 0_0_22_24_22_1_0_0_0_0 |

Most isolates with identical LIN codes (all 10 thresholds) have <100 and often <25 single nucleotide differences, but further single nucleotide analysis may be required for these isolates in cluster/outbreak investigations.

**QC status:** based on KlebNet criteria https://bigsdb.pasteur.fr/klebsiella/genome-quality-check/.
**Genome quality:** Acceptable

| | |
|---|---|
| Species match: | strong [determined with Kleborate] |
| Genome size: | 5,553,576 bp [accepted criteria 4,969,898-6,132,846] |
| Contigs: | 364 [accepted criteria <500] |
| %GC content: | 57.16 [accepted criteria 56.35-57.98] |

### Klebsiella pneumoniae subsp. ozaenae

https://bigsdb.pasteur.fr/cgi-bin/bigsdb/bigsdb.pl?page=info&db=pubmlst_klebsiella_isolates&id=346

#### CLINICAL GENOME REPORT

**Genome identifier:** id-346
**Isolate/laboratory identifier:** CIP 52.211 T
**Year of isolation:** 1931
**Location:** Indonesia

**Source type:** Human
**Host tissue sampled:** Unknown
**Genome report date:** 2026-11-19
**Genome quality:** Acceptable

#### Section 1: Clinical microbiology

**Summary:** *Klebsiella pneumoniae* subsp. *ozaenae* (can cause atrophic rhinitis) with intrinsic ampicillin resistance.

**Organism:** *Klebsiella pneumoniae* subsp. *ozaenae*

**Bacterial typing:** subspecies characterisation and classification to assess isolate similarity
https://pubmlst.org/multilocus-sequence-typing

MLST (Multilocus sequence typing)
Sequence type (ST): 91

**Antibiotic resistance determinants:** Genetically determined resistance mechanisms have been identified. Genetic variants (homologs) are highlighted *. "None found" means no resistance mechanisms have been identified in the antimicrobial resistance databases that exist at the time of reporting. It is best practice to review these with the phenotypic antibiotic susceptibility profile. https://github.com/klebgenomics/Kleborate.

| Drug class | Related genotypes |
| --- | --- |
| Penicillins (expected resistance due to blaSHV) | blaSHV-11 |
| + β-lactamase inhibitor | **None found** |
| Cephalosporins ($3^{rd}$ gen) | **None found** |
| + β-lactamase inhibitor | **None found** |
| Carbapenems | **None found** |
| Porin mutations (multiple drug classes) | **None found** |
| Aminoglycosides | **None found** |
| Fluoroquinolones | **None found** |
| Fosfomycin | **None found** |
| Phenicols | **None found** |
| Polymixins | **None found** |
| Tigecycline | **None found** |
| Trimethoprim | **None found** |
| + Sulfonamides | **None found** |

**Capsule and O typing:** Polysaccharide K and lipopolysaccharide O serotypes as predicted by KL and O genotype
https://github.com/klebgenomics/Kaptive.

*K type*: *Unknown*

*O type*: *O11αβ,2α*

**Virulence factors:** Factors that may lead to increased ability to cause invasive disease
https://github.com/klebgenomics/Kleborate.

Virulence score: 3

**Acquired siderophores:**
Aerobactin: iuc 2A
Salmochelin: None
Yersiniabactin: None

**Other factors:**
Colibactin: None
Hypermucoidy: None

### Section 2: Public health and Infection prevention and control

**Summary:** *Klebsiella pneumoniae* subsp. *ozaenae* related to other isolates.

**Bacterial typing:** subspecies characterisation and classification to assess isolate similarity
https://pubmlst.org/multilocus-sequence-typing

MLST (Multilocus sequence typing)
Sequence type (ST): 91

Sublineage: SL91-Kozaenae

Clonal group: CG91

cgST: 12857

LIN (Life Identification Number): 0_0_439_0_0_0_0_0_1_0
(based on cgMLST scheme with 629 genes)

**Plasmid Inc typing:** Plasmid replicons that are extracted from short sequence read data may be less reliable than from long read data https://cge.food.dtu.dk/services/PlasmidFinder/
Plasmid type: ColRNAI, IncFIA(pBK30683), IncFII(pCoo), pSM22, repB

**Outbreak analysis:** Identifying isolates that are genetically similar and maybe part of a transmission chain https://bigsdb.pasteur.fr/klebsiella/cgmlst-lincodes/.

**Allele based:**
There are 2 related isolates identified with the same LINcode prefix 0_0_439_0_0_0_0_0 (representing the 2 core genome MLST distance threshold) in the database.

| id | isolate | country | year | LINcode |
|---|---|---|---|---|
| 51447 | GCA_000826585.2 | Unknown | 0 | 0_0_439_0_0_0_0_0_0_0 |
| 51448 | GCA_001598715.1 | Unknown | 0 | 0_0_439_0_0_0_0_0_0_0 |
| 346 | CIP 52.211 T | Indonesia | 1931 | 0_0_439_0_0_0_0_0_1_0 |

Most isolates with identical LIN codes (all 10 thresholds) have <100 and often <25 single nucleotide differences, but further single nucleotide analysis may be required for these isolates in cluster/outbreak investigations.

### TECHNICAL GENOME REPORT

**Genome identifier:** id-346
**Isolate/laboratory identifier:** CIP 52.211 T
**Year of isolation:** 1931
**Location:** Indonesia
**Source type:** Human
**Host tissue sampled:** Unknown

**Accession number:** Not defined
**Genome report date:** 2026-11-19
**Sequencing technology:** Illumina
**Genome quality:** Acceptable (detailed below)
**Version control:** Kleborate v3.2.4 analysis on 2026-11-19

**Summary:** *Klebsiella pneumoniae* subsp. *ozaenae* with intrinsic ampicillin resistance. One virulence factor present (aerobactin) and 5 plasmid types (ColRNAI, IncFIA(pBK30683), IncFII(pCoo), pSM22, repB).

**Organism:** *Klebsiella pneumoniae* subsp. *ozaenae*. *Species match: strong*

**Antibiotic resistance determinants:** Resistance determinants identified through Kleborate v3.2.4 analysis on 2026-11-19. Only determinants with >90% coverage and >90% identity shown, also those with imprecise protein matches or reduced coverage will be flagged. Genetic variants (homologs) are highlighted *, also those with imprecise protein matches or reduced coverage will be flagged with ?. "None found" means no resistance mechanisms have been identified in the antimicrobial resistance databases that exist at the time of reporting. † Macrolides and tetracyclines are not recommended for therapy and lack breakpoints to define resistance, so are excluded from the clinical report. Resistance determinants for these classes are included here for non-clinical purposes. https://github.com/klebgenomics/Kleborate.

| Drug class | Related genotypes |
| --- | --- |
| Penicillins (expected resistance due to blaSHV) | blaSHV-11 |
| + β-lactamase inhibitor | **None found** |
| Cephalosporins ($3^{rd}$ gen) | **None found** |
| + β-lactamase inhibitor | **None found** |
| Carbapenems | **None found** |
| Porin mutations (multiple drug classes) | **None found** |
| Aminoglycosides | **None found** |
| Fluoroquinolones | **None found** |
| Fosfomycin | **None found** |
| Phenicols | **None found** |
| Polymixins | **None found** |
| Tigecycline | **None found** |
| Trimethoprim | **None found** |
| + Sulfonamides | **None found** |
| †Macrolides | **None found** |
| †Tetracycline | **None found** |

**Bacterial typing:** subspecies characterisation and classification to assess isolate similarity

MLST (Multilocus sequence typing)
Sequence type (ST): 91

Profile:

| gapA | infB | mdh | pgi | phoE | rpoB | tonB |
| --- | --- | --- | --- | --- | --- | --- |
| 10 | 6 | 1 | 9 | 12 | 4 | 9 |

Sublineage: SL91-Kozaenae

Clonal group: CG91

cgST: 12857

LIN (Life Identification Number): 0_0_439_0_0_0_0_0_1_0
(based on cgMLST scheme with 629 genes)

**Capsule and O typing:** Polysaccharide K and lipopolysaccharide O serotypes as predicted by KL and O genotype https://github.com/klebgenomics/Kaptive.

*K type*: *K4*
Confidence: Untypeable
Problems: ?6+!

*O type*: *O11αβ,2α*
Confidence: Typeable
Problems: !

**Problems key:**

- `?` = the locus was in multiple pieces, possibly due to a poor match or discontiguous assembly. The number of pieces is indicated by the integer directly following the ? symbol.
- `-` = genes expected in the locus were not found.
- `+` = extra genes were found in the locus.
- `*` = one or more expected genes was found but with translated identity below the minimum threshold.
- `!` = one or more genes was found but truncated.

**Virulence factors:** Factors that may lead to increased ability to cause invasive disease https://github.com/klebgenomics/Kleborate.

Virulence score: 3

**Acquired siderophores:**
Aerobactin: iuc 2A
Salmochelin: None
Yersiniabactin: None

**Other factors:**
Colibactin: None
Hypermucoidy: None

**Plasmid Inc typing:** These are identified using PlasmidFinder https://cge.food.dtu.dk/services/PlasmidFinder/
Plasmid type: ColRNAI, IncFIA(pBK30683), IncFII(pCoo), pSM22, repB

**Outbreak analysis:** Identifying isolates that are genetically similar and maybe part of a transmission chain https://bigsdb.pasteur.fr/klebsiella/cgmlst-lincodes/.

**Allele based:**
There are 2 related isolates identified with the same LINcode prefix 0_0_439_0_0_0_0_0 (representing the 2 core genome MLST distance threshold) in the database.

| id | isolate | country | year | LINcode |
|---|---|---|---|---|
| 51447 | GCA_000826585.2 | Unknown | 0 | 0_0_439_0_0_0_0_0_0_0 |
| 51448 | GCA_001598715.1 | Unknown | 0 | 0_0_439_0_0_0_0_0_0_0 |
| 346 | CIP 52.211 T | Indonesia | 1931 | 0_0_439_0_0_0_0_0_1_0 |

Most isolates with identical LIN codes (all 10 thresholds) have <100 and often <25 single nucleotide differences, but further single nucleotide analysis may be required for these isolates in cluster/outbreak investigations.

**QC status:** based on KlebNet criteria https://bigsdb.pasteur.fr/klebsiella/genome-quality-check/.
**Genome quality:** Acceptable

| | |
|---|---|
| Species match: | strong [determined with Kleborate] |
| Genome size: | 5,009,375 bp [accepted criteria 4,969,898-6,132,846] |
| Contigs: | 266 [accepted criteria <500] |
| %GC content: | 57.17 [accepted criteria 56.35-57.98] |

#### KLEBSIELLA PNEUMONIAE SUBSP. RHINOSCLEROMATIS

https://bigsdb.pasteur.fr/cgi-bin/bigsdb/bigsdb.pl?page=info&db=pubmlst_klebsiella_isolates&id=1635

### CLINICAL GENOME REPORT

**Genome identifier:** id-1635
**Isolate/laboratory identifier:** ATCC 13884 T
**Year of isolation:**
**Location:** USA

**Source type:** Unknown
**Host tissue sampled:** Unknown
**Accession number:** ACZD01
**Genome report date:** 2026-11-19
**Genome quality:** Acceptable

#### Section 1: Clinical microbiology

**Summary:** *Klebsiella pneumoniae* subsp. *rhinoscleromatis* (causes rhinoscleroma) with intrinsic ampicillin resistance.

**Organism:** *Klebsiella pneumoniae* subsp. *rhinoscleromatis*

**Bacterial typing:** subspecies characterisation and classification to assess isolate similarity
https://pubmlst.org/multilocus-sequence-typing

MLST (Multilocus sequence typing)
Sequence type (ST): 67

**Antibiotic resistance determinants:** Genetically determined resistance mechanisms have been identified. Genetic variants (homologs) are highlighted *. "None found" means no resistance mechanisms have been identified in the antimicrobial resistance databases that exist at the time of reporting. It is best practice to review these with the phenotypic antibiotic susceptibility profile. https://github.com/klebgenomics/Kleborate.

| Drug class | Related genotypes |
| --- | --- |
| Penicillins (expected resistance due to blaSHV) | blaSHV-206 |
| + β-lactamase inhibitor | **None found** |
| Cephalosporins ($3^{rd}$ gen) | **None found** |
| + β-lactamase inhibitor | **None found** |
| Carbapenems | **None found** |
| Porin mutations (multiple drug classes) | **None found** |
| Aminoglycosides | **None found** |
| Fluoroquinolones | **None found** |
| Fosfomycin | **None found** |
| Phenicols | **None found** |
| Polymixins | **None found** |
| Tigecycline | **None found** |
| Trimethoprim | **None found** |
| + Sulfonamides | **None found** |

**Capsule and O typing:** Polysaccharide K and lipopolysaccharide O serotypes as predicted by KL and O genotype
https://github.com/klebgenomics/Kaptive.

*K type*: *K3*

*O type*: *O2β*

**Virulence factors:** Factors that may lead to increased ability to cause invasive disease
https://github.com/klebgenomics/Kleborate.

Virulence score: 4

**Acquired siderophores:**
Aerobactin: iuc 4
Salmochelin: iro unknown
Yersiniabactin: ybt 11; ICE_rhino (truncated)

**Other factors:**
Colibactin: None
Hypermucoidy: rmp 4; chromosomal

### Section 2: Public health and Infection prevention and control

**Summary:** *Klebsiella pneumoniae* subsp. *rhinoscleromatis* not known to be related to other isolates.

**Bacterial typing:** subspecies characterisation and classification to assess isolate similarity
https://pubmlst.org/multilocus-sequence-typing

MLST (Multilocus sequence typing)
Sequence type (ST): 67

LIN (Life Identification Number): Not defined.

**Plasmid Inc typing:** Plasmid replicons that are extracted from short sequence read data may be less reliable than from long read data https://cge.food.dtu.dk/services/PlasmidFinder/
Plasmid type: ColRNAI, IncFII(Yp)

**Outbreak analysis:** Identifying isolates that are genetically similar and maybe part of a transmission chain
https://bigsdb.pasteur.fr/klebsiella/cgmlst-lincodes/.

LIN (Life Identification Number): Not defined.

### TECHNICAL GENOME REPORT

**Genome identifier:** id-1635
**Isolate/laboratory identifier:** ATCC 13884 T
**Year of isolation:**
**Location:** USA
**Source type:** Unknown
**Host tissue sampled:** Unknown

**Accession number:** ACZD01
**Genome report date:** 2026-11-19
**Sequencing technology:** 454
**Genome quality:** Acceptable (detailed below)
**Version control:** Kleborate v3.2.4 analysis on 2026-11-19

**Summary:** *Klebsiella pneumoniae* subsp. *rhinoscleromatis* with intrinsic ampicillin resistance. Two virulence factors present (aerobactin and yersiniabactin) and 2 plasmid types (ColRNAI, IncFII(Yp)).

**Organism:** *Klebsiella pneumoniae* subsp. *rhinoscleromatis*. *Species match: strong*

**Antibiotic resistance determinants:** Resistance determinants identified through Kleborate v3.2.4 analysis on 2026-11-19. Only determinants with >90% coverage and >90% identity shown, also those with imprecise protein matches or reduced coverage will be flagged. Genetic variants (homologs) are highlighted *, also those with imprecise protein matches or reduced coverage will be flagged with ?. "None found" means no resistance mechanisms have been identified in the antimicrobial resistance databases that exist at the time of reporting. † Macrolides and tetracyclines are not recommended for therapy and lack breakpoints to define resistance, so are excluded from the clinical report. Resistance determinants for these classes are included here for non-clinical purposes. https://github.com/klebgenomics/Kleborate.

| Drug class | Related genotypes |
| --- | --- |
| Penicillins (expected resistance due to blaSHV) | blaSHV-206 |
| + β-lactamase inhibitor | **None found** |
| Cephalosporins ($3^{rd}$ gen) | **None found** |
| + β-lactamase inhibitor | **None found** |
| Carbapenems | **None found** |
| Porin mutations (multiple drug classes) | **None found** |
| Aminoglycosides | **None found** |
| Fluoroquinolones | **None found** |
| Fosfomycin | **None found** |
| Phenicols | **None found** |
| Polymixins | **None found** |
| Tigecycline | **None found** |
| Trimethoprim | **None found** |
| + Sulfonamides | **None found** |
| †Macrolides | **None found** |
| †Tetracycline | **None found** |

**Bacterial typing:** subspecies characterisation and classification to assess isolate similarity

MLST (Multilocus sequence typing)
Sequence type (ST): 67

Profile:

| gapA | infB | mdh | pgi | phoE | rpoB | tonB |
| --- | --- | --- | --- | --- | --- | --- |
| 2 | 1 | 9 | 1 | 15 | 5 | 28 |

LIN (Life Identification Number): Not defined.

**Capsule and O typing:** Polysaccharide K and lipopolysaccharide O serotypes as predicted by KL and O genotype https://github.com/klebgenomics/Kaptive.

*K type*: *K3*
Confidence: Typeable
Problems: ?3!

*O type*: *O2β*
Confidence: Typeable

**Problems key:**

- `?` = the locus was in multiple pieces, possibly due to a poor match or discontiguous assembly. The number of pieces is indicated by the integer directly following the ? symbol.
- `-` = genes expected in the locus were not found.
- `+` = extra genes were found in the locus.
- `*` = one or more expected genes was found but with translated identity below the minimum threshold.
- `!` = one or more genes was found but truncated.

**Virulence factors:** Factors that may lead to increased ability to cause invasive disease https://github.com/klebgenomics/Kleborate.

Virulence score: 4

**Acquired siderophores:**
Aerobactin: iuc 4
Salmochelin: iro unknown
Yersiniabactin: ybt 11; ICE_rhino (truncated)

**Other factors:**
Colibactin: None
Hypermucoidy: rmp 4; chromosomal

**Plasmid Inc typing:** These are identified using PlasmidFinder https://cge.food.dtu.dk/services/PlasmidFinder/
Plasmid type: ColRNAI, IncFII(Yp)

**Outbreak analysis:** Identifying isolates that are genetically similar and maybe part of a transmission chain https://bigsdb.pasteur.fr/klebsiella/cgmlst-lincodes/.

LIN (Life Identification Number): Not defined.

**QC status:** based on KlebNet criteria https://bigsdb.pasteur.fr/klebsiella/genome-quality-check/.
**Genome quality:** Acceptable

| | |
|---|---|
| Species match: | strong [determined with Kleborate] |
| Genome size: | 5,280,675 bp [accepted criteria 4,969,898-6,132,846] |
| Contigs: | 268 [accepted criteria <500] |
| %GC content: | 57.23 [accepted criteria 56.35-57.98] |

##### CAPSULE NULL STRAIN

https://bigsdb.pasteur.fr/cgi-bin/bigsdb/bigsdb.pl?page=info&db=pubmlst_klebsiella_isolates&id=17441

### CLINICAL GENOME REPORT

**Genome identifier:** id-17441
**Isolate/laboratory identifier:** KGMAR-2016-1331
**Year of isolation:** 2016
**Location:** -, Norway

**Source type:** bivalve
**Host tissue sampled:** bivalve
**Genome report date:** 2026-11-16
**Genome quality:** Acceptable

#### Section 1: Clinical microbiology

**Summary:** *Klebsiella pneumoniae* with intrinsic ampicillin resistance.

**Organism:** *Klebsiella pneumoniae*

**Bacterial typing:** subspecies characterisation and classification to assess isolate similarity
https://pubmlst.org/multilocus-sequence-typing

MLST (Multilocus sequence typing)
Sequence type (ST): 29

**Antibiotic resistance determinants:** Genetically determined resistance mechanisms have been identified. Genetic variants (homologs) are highlighted *. "None found" means no resistance mechanisms have been identified in the antimicrobial resistance databases that exist at the time of reporting. It is best practice to review these with the phenotypic antibiotic susceptibility profile. https://github.com/klebgenomics/Kleborate.

| Drug class | Related genotypes |
| --- | --- |
| Penicillins (expected resistance due to blaSHV) | blaSHV-187 |
| + β-lactamase inhibitor | **None found** |
| Cephalosporins ($3^{rd}$ gen) | **None found** |
| + β-lactamase inhibitor | **None found** |
| Carbapenems | **None found** |
| Porin mutations (multiple drug classes) | **None found** |
| Aminoglycosides | **None found** |
| Fluoroquinolones | **None found** |
| Fosfomycin | **None found** |
| Phenicols | **None found** |
| Polymixins | **None found** |
| Tigecycline | **None found** |
| Trimethoprim | **None found** |
| + Sulfonamides | **None found** |

**Capsule and O typing:** Polysaccharide K and lipopolysaccharide O serotypes as predicted by KL and O genotype https://github.com/klebgenomics/Kaptive.

*K type*: *Capsule null*

*O type*: *O13*

**Virulence factors:** Factors that may lead to increased ability to cause invasive disease https://github.com/klebgenomics/Kleborate.

Virulence score: 0

**Acquired siderophores:**
Aerobactin: None
Salmochelin: None
Yersiniabactin: None

**Other factors:**
Colibactin: None
Hypermucoidy: None

### Section 2: Public health and Infection prevention and control

**Summary:** *Klebsiella pneumoniae* related to other isolates.

**Bacterial typing:** subspecies characterisation and classification to assess isolate similarity
https://pubmlst.org/multilocus-sequence-typing

MLST (Multilocus sequence typing)
Sequence type (ST): 29

Sublineage: SL29 Clonal group: CG12985 cgST: 36253

LIN (Life Identification Number): 0_0_137_23_0_0_0_0_1_0
(based on cgMLST scheme with 629 genes)

**Plasmid Inc typing:** Plasmid replicons that are extracted from short sequence read data may be less reliable than from long read data https://cge.food.dtu.dk/services/PlasmidFinder/
Plasmid type: Col(pHAD28), Col440I, IncFIB(K)(pCAV1099-114), IncFIB(pNDM-Mar), IncFII(K), IncHI1B(pNDM-MAR), repB(R1701)

**Outbreak analysis:** Identifying isolates that are genetically similar and maybe part of a transmission chain https://bigsdb.pasteur.fr/klebsiella/cgmlst-lincodes/.

**Allele based:**
There are 2 related isolates identified with the same LINcode prefix 0_0_137_23_0_0_0_0 (representing the 2 core genome MLST distance threshold) in the database.

| id | isolate | country | year | LINcode |
|---|---|---|---|---|
| 42118 | SRR18543882 | Norway | 2016 | 0_0_137_23_0_0_0_0_0_0 |
| 16905 | KGMAR-2016-1201 | Norway | 2016 | 0_0_137_23_0_0_0_0_1_0 |
| 17441 | KGMAR-2016-1331 | Norway | 2016 | 0_0_137_23_0_0_0_0_1_0 |

Most isolates with identical LIN codes (all 10 thresholds) have <100 and often <25 single nucleotide differences, but further single nucleotide analysis may be required for these isolates in cluster/outbreak investigations.

### TECHNICAL GENOME REPORT

**Genome identifier:** id-17441
**Isolate/laboratory identifier:** KGMAR-2016-1331
**Year of isolation:** 2016
**Location:** -, Norway
**Source type:** bivalve
**Host tissue sampled:** bivalve

**Accession number:** Not defined
**Genome report date:** 2026-11-16
**Sequencing technology:** Unknown
**Genome quality:** Acceptable (detailed below)
**Version control:** Kleborate v3.2.4 analysis on 2026-03-15

**Summary:** *Klebsiella pneumoniae* with intrinsic ampicillin resistance. No virulence factors present and 7 plasmid types (Col(pHAD28), Col440I, IncFIB(K)(pCAV1099-114), IncFIB(pNDM-Mar), IncFII(K), IncHI1B(pNDM-MAR), repB(R1701)).

**Organism:** *Klebsiella pneumoniae. Species match: strong*

**Antibiotic resistance determinants:** Resistance determinants identified through Kleborate v3.2.4 analysis on 2026-03-15. Only determinants with >90% coverage and >90% identity shown, also those with imprecise protein matches or reduced coverage will be flagged. Genetic variants (homologs) are highlighted *, also those with imprecise protein matches or reduced coverage will be flagged with ?. "None found" means no resistance mechanisms have been identified in the antimicrobial resistance databases that exist at the time of reporting. † Macrolides and tetracyclines are not recommended for therapy and lack breakpoints to define resistance, so are excluded from the clinical report. Resistance determinants for these classes are included here for non-clinical purposes. https://github.com/klebgenomics/Kleborate.

| Drug class | Related genotypes |
| --- | --- |
| Penicillins (expected resistance due to blaSHV) | blaSHV-187 |
| + β-lactamase inhibitor | **None found** |
| Cephalosporins ($3^{rd}$ gen) | **None found** |
| + β-lactamase inhibitor | **None found** |
| Carbapenems | **None found** |
| Porin mutations (multiple drug classes) | **None found** |
| Aminoglycosides | **None found** |
| Fluoroquinolones | **None found** |
| Fosfomycin | **None found** |
| Phenicols | **None found** |
| Polymixins | **None found** |
| Tigecycline | **None found** |
| Trimethoprim | **None found** |
| + Sulfonamides | **None found** |
| †Macrolides | **None found** |
| †Tetracycline | **None found** |

**Bacterial typing:** subspecies characterisation and classification to assess isolate similarity

MLST (Multilocus sequence typing)
Sequence type (ST): 29

Profile:

| gapA | infB | mdh | pgi | phoE | rpoB | tonB |
| --- | --- | --- | --- | --- | --- | --- |
| 2 | 3 | 2 | 2 | 6 | 4 | 4 |

Sublineage: SL29

Clonal group: CG12985

cgST: 36253

LIN (Life Identification Number): 0_0_137_23_0_0_0_0_1_0
(based on cgMLST scheme with 629 genes)

**Capsule and O typing:** Polysaccharide K and lipopolysaccharide O serotypes as predicted by KL and O genotype https://github.com/klebgenomics/Kaptive.

*K type*: *Capsule null*
Confidence: Typeable
Problems: ?4!

*O type*: *O13*
Confidence: Typeable
Problems: !

**Problems key:**

- `?` = the locus was in multiple pieces, possibly due to a poor match or discontiguous assembly. The number of pieces is indicated by the integer directly following the ? symbol.
- `-` = genes expected in the locus were not found.
- `+` = extra genes were found in the locus.
- `*` = one or more expected genes was found but with translated identity below the minimum threshold.
- `!` = one or more genes was found but truncated.

**Virulence factors:** Factors that may lead to increased ability to cause invasive disease https://github.com/klebgenomics/Kleborate.

Virulence score: 0

**Acquired siderophores:**
Aerobactin: None
Salmochelin: None
Yersiniabactin: None

**Other factors:**
Colibactin: None
Hypermucoidy: None

**Plasmid Inc typing:** These are identified using PlasmidFinder https://cge.food.dtu.dk/services/PlasmidFinder/
Plasmid type: Col(pHAD28), Col440I, IncFIB(K)(pCAV1099-114), IncFIB(pNDM-Mar), IncFII(K), IncHI1B(pNDM-MAR), repB(R1701)

**Outbreak analysis:** Identifying isolates that are genetically similar and maybe part of a transmission chain https://bigsdb.pasteur.fr/klebsiella/cgmlst-lincodes/.

**Allele based:**
There are 2 related isolates identified with the same LINcode prefix 0_0_137_23_0_0_0_0 (representing the 2 core genome MLST distance threshold) in the database.

| id | isolate | country | year | LINcode |
|---|---|---|---|---|
| 42118 | SRR18543882 | Norway | 2016 | 0_0_137_23_0_0_0_0_0_0 |
| 16905 | KGMAR-2016-1201 | Norway | 2016 | 0_0_137_23_0_0_0_0_1_0 |
| 17441 | KGMAR-2016-1331 | Norway | 2016 | 0_0_137_23_0_0_0_0_1_0 |

Most isolates with identical LIN codes (all 10 thresholds) have <100 and often <25 single nucleotide differences, but further single nucleotide analysis may be required for these isolates in cluster/outbreak investigations.

**QC status:** based on KlebNet criteria https://bigsdb.pasteur.fr/klebsiella/genome-quality-check/.
**Genome quality:** Acceptable

| | |
|---|---|
| Species match: | strong [determined with Kleborate] |
| Genome size: | 5,569,855 bp [accepted criteria 4,969,898-6,132,846] |
| Contigs: | 138 [accepted criteria <500] |
| %GC content: | 57.07 [accepted criteria 56.35-57.98] |

#### OTHER STRAINS NOT IN ANY OF THESE CATEGORIES

*Klebsiella pneumoniae* – non-hypervirulent or multidrug resistant

https://bigsdb.pasteur.fr/cgi-bin/bigsdb/bigsdb.pl?page=info&db=pubmlst_klebsiella_isolates&id=72520

### CLINICAL GENOME REPORT

**Genome identifier:** id-72520
**Isolate/laboratory identifier:** F54B
**Year of isolation:** 2022
**Location:** Dutsin-Ma, Nigeria

**Source type:** Animal
**Host tissue sampled:** Cow
**Genome report date:** 2026-11-20
**Genome quality:** Acceptable

#### Section 1: Clinical microbiology

**Summary:** *Klebsiella pneumoniae* with intrinsic ampicillin resistance.

**Organism:** *Klebsiella pneumoniae*

**Bacterial typing:** subspecies characterisation and classification to assess isolate similarity
https://pubmlst.org/multilocus-sequence-typing

MLST (Multilocus sequence typing)
Sequence type (ST): 20

**Antibiotic resistance determinants:** Genetically determined resistance mechanisms have been identified. Genetic variants (homologs) are highlighted *. "None found" means no resistance mechanisms have been identified in the antimicrobial resistance databases that exist at the time of reporting. It is best practice to review these with the phenotypic antibiotic susceptibility profile. https://github.com/klebgenomics/Kleborate.

| Drug class | Related genotypes |
| --- | --- |
| Penicillins (expected resistance due to blaSHV) | blaSHV-187 |
| + β-lactamase inhibitor | **None found** |
| Cephalosporins ($3^{rd}$ gen) | **None found** |
| + β-lactamase inhibitor | **None found** |
| Carbapenems | **None found** |
| Porin mutations (multiple drug classes) | **None found** |
| Aminoglycosides | strB.v1 |
| Fluoroquinolones | qnrS1 |
| Fosfomycin | **None found** |
| Phenicols | **None found** |
| Polymixins | **None found** |
| Tigecycline | **None found** |
| Trimethoprim | dfrA14.v2 |
| + Sulfonamides | sul2 |

**Capsule and O typing:** Polysaccharide K and lipopolysaccharide O serotypes as predicted by KL and O genotype
https://github.com/klebgenomics/Kaptive.

*K type*: *K28*

*O type*: *O1αβ,2β*

**Virulence factors:** Factors that may lead to increased ability to cause invasive disease
https://github.com/klebgenomics/Kleborate.

Virulence score: 0

**Acquired siderophores:**
Aerobactin: None
Salmochelin: None
Yersiniabactin: None

**Other factors:**
Colibactin: None
Hypermucoidy: None

### Section 2: Public health and Infection prevention and control

**Summary:** *Klebsiella pneumoniae* related to other isolates.

**Bacterial typing:** subspecies characterisation and classification to assess isolate similarity
https://pubmlst.org/multilocus-sequence-typing

MLST (Multilocus sequence typing)
Sequence type (ST): 20

Sublineage: SL17 Clonal group: CG20 cgST: 48279

LIN (Life Identification Number): 0_0_22_2_218_0_0_0_0_0
(based on cgMLST scheme with 629 genes)

**Plasmid Inc typing:** Plasmid replicons that are extracted from short sequence read data may be less reliable than from long read data https://cge.food.dtu.dk/services/PlasmidFinder/
Plasmid type: Col(pHAD28), Col440I, Col440II, IncFIB(K), IncFII(pKP91), IncY

**Outbreak analysis:** Identifying isolates that are genetically similar and maybe part of a transmission chain https://bigsdb.pasteur.fr/klebsiella/cgmlst-lincodes/.

**Allele based:**
There are 4 related isolates identified with the same LINcode prefix 0_0_22_2_218_0_0_0 (representing the 2 core genome MLST distance threshold) in the database.

| id | isolate | country | year | LINcode |
|---|---|---|---|---|
| 72518 | F54 | Nigeria | 2022 | 0_0_22_2_218_0_0_0_0_0 |
| 72519 | F54A | Nigeria | 2022 | 0_0_22_2_218_0_0_0_0_0 |
| 72520 | F54B | Nigeria | 2022 | 0_0_22_2_218_0_0_0_0_0 |
| 72521 | F154A | Nigeria | 2022 | 0_0_22_2_218_0_0_0_0_0 |
| 72522 | F154B | Nigeria | 2022 | 0_0_22_2_218_0_0_0_0_0 |

Most isolates with identical LIN codes (all 10 thresholds) have <100 and often <25 single nucleotide differences, but further single nucleotide analysis may be required for these isolates in cluster/outbreak investigations.

### TECHNICAL GENOME REPORT

**Genome identifier:** id-72520
**Isolate/laboratory identifier:** F54B
**Year of isolation:** 2022
**Location:** Dutsin-Ma, Nigeria
**Source type:** Animal
**Host tissue sampled:** Cow

**Accession number:** Not defined
**Genome report date:** 2026-11-20
**Sequencing technology:** Illumina
**Genome quality:** Acceptable (detailed below)
**Version control:** Kleborate v3.2.4 analysis on 2026-11-20

**Summary:** *Klebsiella pneumoniae* with intrinsic ampicillin resistance. No virulence factors present and 6 plasmid types (Col(pHAD28), Col440I, Col440II, IncFIB(K), IncFII(pKP91), IncY).

**Organism:** *Klebsiella pneumoniae. Species match: strong*

**Antibiotic resistance determinants:** Resistance determinants identified through Kleborate v3.2.4 analysis on 2026-11-20. Only determinants with >90% coverage and >90% identity shown, also those with imprecise protein matches or reduced coverage will be flagged. Genetic variants (homologs) are highlighted *, also those with imprecise protein matches or reduced coverage will be flagged with ?. "None found" means no resistance mechanisms have been identified in the antimicrobial resistance databases that exist at the time of reporting. † Macrolides and tetracyclines are not recommended for therapy and lack breakpoints to define resistance, so are excluded from the clinical report. Resistance determinants for these classes are included here for non-clinical purposes. https://github.com/klebgenomics/Kleborate.

| Drug class | Related genotypes |
| --- | --- |
| Penicillins (expected resistance due to blaSHV) | blaSHV-187 |
| + β-lactamase inhibitor | **None found** |
| Cephalosporins ($3^{rd}$ gen) | **None found** |
| + β-lactamase inhibitor | **None found** |
| Carbapenems | **None found** |
| Porin mutations (multiple drug classes) | **None found** |
| Aminoglycosides | strB.v1 |
| Fluoroquinolones | qnrS1 |
| Fosfomycin | **None found** |
| Phenicols | **None found** |
| Polymixins | **None found** |
| Tigecycline | **None found** |
| Trimethoprim | dfrA14.v2 |
| + Sulfonamides | sul2 |
| †Macrolides | **None found** |
| †Tetracycline | tet(A).v1 |

**Bacterial typing:** subspecies characterisation and classification to assess isolate similarity

MLST (Multilocus sequence typing)
Sequence type (ST): 20

Profile:

| gapA | infB | mdh | pgi | phoE | rpoB | tonB |
| --- | --- | --- | --- | --- | --- | --- |
| 2 | 3 | 1 | 1 | 4 | 4 | 4 |

Sublineage: SL17

Clonal group: CG20

cgST: 48279

LIN (Life Identification Number): 0_0_22_2_218_0_0_0_0_0
(based on cgMLST scheme with 629 genes)

**Capsule and O typing:** Polysaccharide K and lipopolysaccharide O serotypes as predicted by KL and O genotype https://github.com/klebgenomics/Kaptive.

*K type*: *K28*
Confidence: Typeable
Problems: ?2

*O type*: *O1αβ,2β*
Confidence: Typeable

**Problems key:**

- `?` = the locus was in multiple pieces, possibly due to a poor match or discontiguous assembly. The number of pieces is indicated by the integer directly following the ? symbol.
- `-` = genes expected in the locus were not found.
- `+` = extra genes were found in the locus.
- `*` = one or more expected genes was found but with translated identity below the minimum threshold.
- `!` = one or more genes was found but truncated.

**Virulence factors:** Factors that may lead to increased ability to cause invasive disease https://github.com/klebgenomics/Kleborate.

Virulence score: 0

**Acquired siderophores:**
Aerobactin: None
Salmochelin: None
Yersiniabactin: None

**Other factors:**
Colibactin: None
Hypermucoidy: None

**Plasmid Inc typing:** These are identified using PlasmidFinder https://cge.food.dtu.dk/services/PlasmidFinder/
Plasmid type: Col(pHAD28), Col440I, Col440II, IncFIB(K), IncFII(pKP91), IncY

**Outbreak analysis:** Identifying isolates that are genetically similar and maybe part of a transmission chain https://bigsdb.pasteur.fr/klebsiella/cgmlst-lincodes/.

**Allele based:**
There are 4 related isolates identified with the same LINcode prefix 0_0_22_2_218_0_0_0 (representing the 2 core genome MLST distance threshold) in the database.

| id | isolate | country | year | LINcode |
|---|---|---|---|---|
| 72518 | F54 | Nigeria | 2022 | 0_0_22_2_218_0_0_0_0_0 |
| 72519 | F54A | Nigeria | 2022 | 0_0_22_2_218_0_0_0_0_0 |
| 72520 | F54B | Nigeria | 2022 | 0_0_22_2_218_0_0_0_0_0 |
| 72521 | F154A | Nigeria | 2022 | 0_0_22_2_218_0_0_0_0_0 |
| 72522 | F154B | Nigeria | 2022 | 0_0_22_2_218_0_0_0_0_0 |

Most isolates with identical LIN codes (all 10 thresholds) have <100 and often <25 single nucleotide differences, but further single nucleotide analysis may be required for these isolates in cluster/outbreak investigations.

**QC status:** based on KlebNet criteria https://bigsdb.pasteur.fr/klebsiella/genome-quality-check/.
**Genome quality:** Acceptable

| | |
|---|---|
| Species match: | strong [determined with Kleborate] |
| Genome size: | 5,381,391 bp [accepted criteria 4,969,898-6,132,846] |
| Contigs: | 198 [accepted criteria <500] |
| %GC content: | 57.36 [accepted criteria 56.35-57.98] |

*Klebsiella varicola*

https://bigsdb.pasteur.fr/cgi-bin/bigsdb/bigsdb.pl?page=info&db=pubmlst_klebsiella_isolates&id=4421

### CLINICAL GENOME REPORT

**Genome identifier:** id-4421
**Isolate/laboratory identifier:** SB5375
**Year of isolation:** 2015
**Location:** Madagascar

**Source type:** pregnant woman
**Host tissue sampled:** Fecal sample
**Genome report date:** 2026-11-16
**Genome quality:** Acceptable

#### Section 1: Clinical microbiology

**Summary:** *Klebsiella variicola* subsp. *variicola* with intrinsic ampicillin resistance.

**Organism:** *Klebsiella variicola* subsp. *variicola*

**Bacterial typing:** subspecies characterisation and classification to assess isolate similarity
https://pubmlst.org/multilocus-sequence-typing

MLST (Multilocus sequence typing)
Sequence type (ST): 2463

**Antibiotic resistance determinants:** Genetically determined resistance mechanisms have been identified. Genetic variants (homologs) are highlighted *. "None found" means no resistance mechanisms have been identified in the antimicrobial resistance databases that exist at the time of reporting. It is best practice to review these with the phenotypic antibiotic susceptibility profile. https://github.com/klebgenomics/Kleborate.

| Drug class | Related genotypes |
| --- | --- |
| Penicillins (expected resistance due to blaSHV) | blaLEN-17 |
| + β-lactamase inhibitor | **None found** |
| Cephalosporins ($3^{rd}$ gen) | **None found** |
| + β-lactamase inhibitor | **None found** |
| Carbapenems | **None found** |
| Porin mutations (multiple drug classes) | OmpK36:p.Ala183fs |
| Aminoglycosides | **None found** |
| Fluoroquinolones | **None found** |
| Fosfomycin | **None found** |
| Phenicols | **None found** |
| Polymixins | **None found** |
| Tigecycline | **None found** |
| Trimethoprim | **None found** |
| + Sulfonamides | **None found** |

**Capsule and O typing:** Polysaccharide K and lipopolysaccharide O serotypes as predicted by KL and O genotype
https://github.com/klebgenomics/Kaptive.

*K type*: *unknown (KL107)*

*O type*: *O5*

**Virulence factors:** Factors that may lead to increased ability to cause invasive disease
https://github.com/klebgenomics/Kleborate.

Virulence score: 0

**Acquired siderophores:**
Aerobactin: None
Salmochelin: None
Yersiniabactin: None

**Other factors:**
Colibactin: None
Hypermucoidy: None

### Section 2: Public health and Infection prevention and control

**Summary:** *Klebsiella variicola* subsp. *variicola* not known to be related to other isolates.

**Bacterial typing:** subspecies characterisation and classification to assess isolate similarity
https://pubmlst.org/multilocus-sequence-typing

MLST (Multilocus sequence typing)
Sequence type (ST): 2463

Sublineage: SL10913

Clonal group: CG11643

cgST: 13104

LIN (Life Identification Number): 1_0_459_0_0_0_0_0_0_0
(based on cgMLST scheme with 629 genes)

**Plasmid Inc typing:** Plasmid replicons that are extracted from short sequence read data may be less reliable than from long read data https://cge.food.dtu.dk/services/PlasmidFinder/
Plasmid type: IncFIB(pKPHS1)

**Outbreak analysis:** Identifying isolates that are genetically similar and maybe part of a transmission chain
https://bigsdb.pasteur.fr/klebsiella/cgmlst-lincodes/.

**Allele based:**
There are 0 related isolates identified with the same LINcode prefix 1_0_459_0_0_0_0_0 (representing the 2 core genome MLST distance threshold) in the database.

### TECHNICAL GENOME REPORT

**Genome identifier:** id-4421
**Isolate/laboratory identifier:** SB5375
**Year of isolation:** 2015
**Location:** Madagascar
**Source type:** pregnant woman
**Host tissue sampled:** Fecal sample

**Accession number:** Not defined
**Genome report date:** 2026-11-17
**Sequencing technology:** Unknown
**Genome quality:** Acceptable (detailed below)
**Version control:** Kleborate v3.2.4 analysis on 2026-10-15

**Summary:** *Klebsiella variicola* subsp. *variicola* with intrinsic ampicillin resistance. No virulence factors present and 1 plasmid type (IncFIB(pKPHS1)).

**Organism:** *Klebsiella variicola* subsp. *variicola*. *Species match: strong*

**Antibiotic resistance determinants:** Resistance determinants identified through Kleborate v3.2.4 analysis on 2026-10-15. Only determinants with >90% coverage and >90% identity shown, also those with imprecise protein matches or reduced coverage will be flagged. Genetic variants (homologs) are highlighted *, also those with imprecise protein matches or reduced coverage will be flagged with ?. "None found" means no resistance mechanisms have been identified in the antimicrobial resistance databases that exist at the time of reporting. † Macrolides and tetracyclines are not recommended for therapy and lack breakpoints to define resistance, so are excluded from the clinical report. Resistance determinants for these classes are included here for non-clinical purposes. https://github.com/klebgenomics/Kleborate.

| Drug class | Related genotypes |
| --- | --- |
| Penicillins (expected resistance due to blaSHV) | blaLEN-17 |
| + β-lactamase inhibitor | **None found** |
| Cephalosporins ($3^{rd}$ gen) | **None found** |
| + β-lactamase inhibitor | **None found** |
| Carbapenems | **None found** |
| Porin mutations (multiple drug classes) | OmpK36:p.Ala183fs |
| Aminoglycosides | **None found** |
| Fluoroquinolones | **None found** |
| Fosfomycin | **None found** |
| Phenicols | **None found** |
| Polymixins | **None found** |
| Tigecycline | **None found** |
| Trimethoprim | **None found** |
| + Sulfonamides | **None found** |
| †Macrolides | **None found** |
| †Tetracycline | **None found** |

**Bacterial typing:** subspecies characterisation and classification to assess isolate similarity

MLST (Multilocus sequence typing)
Sequence type (ST): 2463

Profile:

| gapA | infB | mdh | pgi | phoE | rpoB | tonB |
| --- | --- | --- | --- | --- | --- | --- |
| 16 | 18 | 21 | 38 | 47 | 17 | 67 |

Sublineage: SL10913

Clonal group: CG11643

cgST: 13104

LIN (Life Identification Number): 1_0_459_0_0_0_0_0_0_0
(based on cgMLST scheme with 629 genes)

**Capsule and O typing:** Polysaccharide K and lipopolysaccharide O serotypes as predicted by KL and O genotype https://github.com/klebgenomics/Kaptive.

*K type*: *unknown (KL107)*
Confidence: Typeable
Problems: ?2

*O type*: *O5*
Confidence: Typeable

**Problems key:**

- `?` = the locus was in multiple pieces, possibly due to a poor match or discontiguous assembly. The number of pieces is indicated by the integer directly following the ? symbol.
- `-` = genes expected in the locus were not found.
- `+` = extra genes were found in the locus.
- `*` = one or more expected genes was found but with translated identity below the minimum threshold.
- `!` = one or more genes was found but truncated.

**Virulence factors:** Factors that may lead to increased ability to cause invasive disease https://github.com/klebgenomics/Kleborate.

Virulence score: 0

**Acquired siderophores:**
Aerobactin: None
Salmochelin: None
Yersiniabactin: None

**Other factors:**
Colibactin: None
Hypermucoidy: None

**Plasmid Inc typing:** These are identified using PlasmidFinder https://cge.food.dtu.dk/services/PlasmidFinder/
Plasmid type: IncFIB(pKPHS1)

**Outbreak analysis:** Identifying isolates that are genetically similar and maybe part of a transmission chain https://bigsdb.pasteur.fr/klebsiella/cgmlst-lincodes/.

**Allele based:**
There are 0 related isolates identified with the same LINcode prefix 1_0_459_0_0_0_0_0 (representing the 2 core genome MLST distance threshold) in the database.

**QC status:** based on KlebNet criteria https://bigsdb.pasteur.fr/klebsiella/genome-quality-check/.
**Genome quality:** Acceptable

| | |
|---|---|
| Species match: | strong [determined with Kleborate] |
| Genome size: | 5,554,336 bp [accepted criteria 4,969,898-6,132,846] |
| Contigs: | 58 [accepted criteria <500] |
| %GC content: | 57.35 [accepted criteria 56.35-57.98] |

https://bigsdb.pasteur.fr/cgi-bin/bigsdb/bigsdb.pl?page=info&db=pubmlst_klebsiella_isolates&id=1710

##### POOR QUALITY GENOME

https://bigsdb.pasteur.fr/cgi-bin/bigsdb/bigsdb.pl?page=info&db=pubmlst_klebsiella_isolates&id=1710

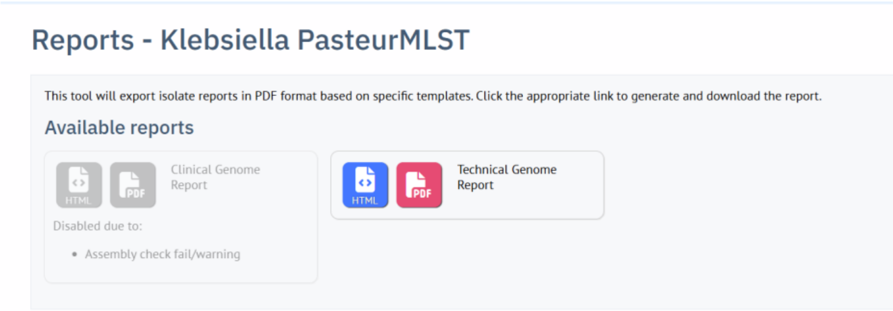


#### TECHNICAL GENOME REPORT

**Genome identifier:** id-1710
**Isolate/laboratory identifier:** CH137
**Year of isolation:** 1999
**Location:** Reims, France
**Source type:** Human
**Host tissue sampled:** Respiratory

**Accession number:** Not defined
**Genome report date:** 2026-11-19
**Sequencing technology:** Illumina
**Genome quality:** Poor (detailed below)
**Version control:** Kleborate v3.2.4 analysis on 2026-11-19

**Summary:** *Klebsiella pneumoniae* subsp. *ozaenae* with intrinsic ampicillin resistance. One virulence factor present (aerobactin) and 9 plasmid types (ColRNAI, IncFIA(HI1), IncFII(pHN7A8), IncFII(pKP91), IncFII(pSE11), IncR, pSM22, repB, repB(R1701)).

**Organism:** *Klebsiella pneumoniae* subsp. *ozaenae*. *Species match: strong*

**Antibiotic resistance determinants:** Resistance determinants identified through Kleborate v3.2.4 analysis on 2026-11-19. Only determinants with >90% coverage and >90% identity shown, also those with imprecise protein matches or reduced coverage will be flagged. Genetic variants (homologs) are highlighted *, also those with imprecise protein matches or reduced coverage will be flagged with ?. "None found" means no resistance mechanisms have been identified in the antimicrobial resistance databases that exist at the time of reporting. † Macrolides and tetracyclines are not recommended for therapy and lack breakpoints to define resistance, so are excluded from the clinical report. Resistance determinants for these classes are included here for non-clinical purposes. https://github.com/klebgenomics/Kleborate.

| Drug class | Related genotypes |
| --- | --- |
| Penicillins (expected resistance due to blaSHV) | **None found** |
| + β-lactamase inhibitor | **None found** |
| Cephalosporins ($3^{rd}$ gen) | **None found** |
| + β-lactamase inhibitor | **None found** |
| Carbapenems | **None found** |
| Porin mutations (multiple drug classes) | **None found** |
| Aminoglycosides | **None found** |
| Fluoroquinolones | **None found** |
| Fosfomycin | **None found** |
| Phenicols | **None found** |
| Polymixins | **None found** |
| Tigecycline | **None found** |
| Trimethoprim | **None found** |
| + Sulfonamides | **None found** |
| †Macrolides | **None found** |
| †Tetracycline | **None found** |

**Bacterial typing:** subspecies characterisation and classification to assess isolate similarity

MLST (Multilocus sequence typing)
Sequence type (ST): 90

Profile:

| gapA | infB | mdh | pgi | phoE | rpoB | tonB |
| --- | --- | --- | --- | --- | --- | --- |
| 10 | 6 | 1 | 9 | 12 | 4 | 29 |

LIN (Life Identification Number): Not defined.

**Capsule and O typing:** Polysaccharide K and lipopolysaccharide O serotypes as predicted by KL and O genotype https://github.com/klebgenomics/Kaptive.

*K type*: *K4*
Confidence: Untypeable
Problems: ?6+!

*O type*: *O11α,2α*
Confidence: Typeable
Problems: !

**Problems key:**

- `?` = the locus was in multiple pieces, possibly due to a poor match or discontiguous assembly. The number of pieces is indicated by the integer directly following the ? symbol.
- `-` = genes expected in the locus were not found.
- `+` = extra genes were found in the locus.
- `*` = one or more expected genes was found but with translated identity below the minimum threshold.
- `!` = one or more genes was found but truncated.

**Virulence factors:** Factors that may lead to increased ability to cause invasive disease https://github.com/klebgenomics/Kleborate.

Virulence score: 3

**Acquired siderophores:**
Aerobactin: iuc 2A
Salmochelin: None
Yersiniabactin: None

**Other factors:**
Colibactin: None
Hypermucoidy: rmp 2A; plasmid/chr (incomplete) (truncated)

**Plasmid Inc typing:** These are identified using PlasmidFinder https://cge.food.dtu.dk/services/PlasmidFinder/
Plasmid type: ColRNAI, IncFIA(HI1), IncFII(pHN7A8), IncFII(pKP91), IncFII(pSE11), IncR, pSM22, repB, repB(R1701)

**Outbreak analysis:** Identifying isolates that are genetically similar and maybe part of a transmission chain https://bigsdb.pasteur.fr/klebsiella/cgmlst-lincodes/.

LIN (Life Identification Number): Not defined.

**QC status:** based on KlebNet criteria https://bigsdb.pasteur.fr/klebsiella/genome-quality-check/.
**Genome quality:** Poor

| | |
| --- | --- |
| Species match: | strong [determined with Kleborate] |
| Genome size: | 5,419,179 bp [accepted criteria 4,969,898-6,132,846] |
| Contigs: | 564 [accepted criteria <500] |
| %GC content: | 56.78 [accepted criteria 56.35-57.98] |
